# NULISA-Based Plasma Proteomic Signatures of Regional Synaptic Loss in Alzheimer’s Disease and Cognitive Decline

**DOI:** 10.64898/2026.12.13.26370367

**Authors:** Soha Alali, Charles Carron, Amirhossein Ghodrati, Greet Vanderlinden, Marie Rüthing, Gunther Hartmann, Mathieu Vandenbulcke, Rik Vandenberghe, Susanne V. Schmidt, Koen Van Laere, Koen Poesen

**Author notes:** Corresponding author: Prof. Dr. Koen Poesen, Laboratory for Molecular Neurobiomarker Research, Department of Neurosciences, KU Leuven, ON5 Herestraat 49 box 1022, 3000 Leuven, Belgium. These authors contributed equally to this work and share first authorship (Soha Alali, Charles Carron). These authors contributed equally to this work and share last authorship (Koen Van Laere, Koen Poesen).

## Abstract

**INTRODUCTION:** Synaptic loss is a key driver of cognitive decline, yet related plasma biomarkers remain largely unexplored. We combined ^18^F-SynVesT-1 SV2A PET with NULISA proteomics to identify plasma protein signatures associated with regional synaptic density.

**METHODS:** 86 individuals with cognitive decline were included (44 with Alzheimer’s disease (AD) and 42 non-AD). The NULISA-based plasma proteomic profile, constituted by factor analysis of NULISA quantification values into seven covarying factors, was related to ^18^F-SynVesT-1 PET. Loading-weighted composite scores were correlated with partial-volume-corrected standardized uptake value ratios referenced to the centrum semiovale (SUVR_CSO_) using age- and sex-adjusted volume-of-interest and voxelwise analyses.

**RESULTS:** In AD, higher Factor 2 primary scores (pTau species, MAPT) were associated with lower SUVR_CSO_ across bilateral posterior parietotemporal cortex (k_E_=9417; peak T=5.78); brain-derived (BD)-pTau-217 demonstrated the largest pTau cluster (k_E_=6733; peak T=6.63). Higher Factor 5 primary scores (KLK6, NPTXR) were associated with lower SUVR_CSO_ in left anteromedial temporal cortex (k_E_=1819; peak T=4.65), whereas Factor 5 secondary scores (TAFA5, Aβ peptides, FABP3) were associated with lower SUVR_CSO_ in the anterior cingulate and medial orbitofrontal regions. KLK6 correlated inversely with entorhinal SUVR_CSO_ (ρ=-0.47; *p*=0.03). Across the full cohort, higher Factor 2 primary scores were associated with lower SUVR_CSO_ throughout bilateral parietotemporal cortex and precuneus (k_E_=18011; peak T=5.51), while Factor 2 secondary scores (BD-MAPT, GFAP) were associated with lower left parietotemporal SUVR_CSO_ (k_E_=5010; peak T=5.58).

**DISCUSSION:** Plasma proteomic signatures were associated with regional synaptic density, particularly in AD, warranting validation as complementary biomarkers.

**Trial registration:** ClinicalTrials.gov, NCT05384353.

## 1 Introduction

Synaptic loss is one of the pathological hallmarks most closely associated with cognitive impairment in neurodegenerative disorders [1–4]. Post-mortem studies have demonstrated marked reductions in synaptic markers in Alzheimer’s disease (AD), frontotemporal dementia (FTD), and dementia with Lewy bodies (DLB), often exceeding the extent of neuronal loss and correlating strongly with clinical severity [1,5]. More recently, positron emission tomography (PET) tracers targeting synaptic vesicle glycoprotein 2A (SV2A), a ubiquitously expressed presynaptic vesicle protein, have enabled the *in vivo* assessment of synaptic density in the human brain [6,7]. SV2A PET studies have consistently demonstrated region-specific synaptic loss in AD, including temporoparietal and medial temporal regions, and have further revealed reduced synaptic density in FTD and DLB [3,4,8,9], supporting synaptic degeneration as a common downstream substrate of cognitive decline across neurodegenerative diseases.

The development of fluid biomarkers reflecting synaptic pathology is a major priority in neurodegenerative disease research [10]. Although SV2A PET provides a direct and biologically relevant measure of synaptic density *in vivo* through binding presynaptic SV2A proteins, its widespread implementation is limited by cost, availability, and the need for specialized imaging infrastructure [7]. Blood-based biomarkers could offer a scalable and minimally invasive alternative for screening and monitoring disease progression [10]. As synaptic loss is shared across neurodegenerative disorders, it is relevant to determine which circulating proteins, both disease-specific and those reflecting shared processes, relate to synaptic density, and whether they could be combined to support differential diagnosis.

Several studies have investigated the relationship between fluid biomarkers and synaptic loss measured either neuropathologically or by SV2A PET [11,12]. In AD, cerebrospinal fluid markers of Tau pathology, astrocytic activation, and synaptic dysfunction, including pTau species, glial fibrillary acidic protein (GFAP), neurogranin (Ng), vesicle-associated membrane protein 2 (VAMP-2), and neuronal pentraxins, have been associated with reduced synaptic density or synaptic pathology [11,13,14]. More recently, we demonstrated associations between a selected set of plasma biomarkers, including GFAP and VAMP2, with lower SV2A binding (quantified by ^11^C-UCB-J PET) in older adults without dementia [12]. Despite the emergence of highly multiplexed proteomic platforms capable of comprehensive plasma profiling, it remains largely unknown whether broad plasma proteomic signatures reflect synaptic loss in cognitively impaired individuals across the spectrum of neurodegenerative disorders, including AD, FTD, and DLB [15]. This knowledge gap limits the development of scalable blood-based biomarkers that could facilitate the detection, monitoring, and stratification of synaptic degeneration.

In this study, we combined ^18^F-SynVesT-1 SV2A PET imaging with NULISA-based plasma proteomic profiling in a clinically representative cohort of individuals spanning the spectrum of cognitive impairment to investigate whether circulating protein signatures reflect regional synaptic loss in the living human brain. We hypothesized that specific plasma proteomic profiles would correlate with regional SV2A PET measures both across and within diagnostic groups and would provide biological insights into the molecular mechanisms underlying synaptic degeneration. By applying a highly multiplexed proteomic platform with attomolar sensitivity (NULISAseq CNS Disease Panel 120 v2) [15], we aimed to identify scalable blood-based biomarkers associated with the extent of synaptic loss in neurodegenerative disease.

## 2 Methods

### 2.1 Participants

Patients with available plasma samples were drawn from a larger cohort, as previously described [16]. In short, between October 2023 and May 2025, ^18^F-SynVesT-1 PET and same-day blood sampling were carried out in 86 individuals with cognitive decline of unknown origin who underwent ^18^F-FDG PET imaging for clinical diagnostic reasons. Demographic and clinical data, including age, sex, Mini-Mental State Examination (MMSE) score, and Clinical Dementia Rating– Sum of Boxes (CDR-SB) score, were collected within 3 months of ^18^F-SynVesT-1 PET imaging.

The diagnostic classification used in the current report is based on the diagnosis made at the memory clinic based on detailed clinical investigations encompassing clinical-neurological evaluation, neuropsychological assessment, ^18^F-FDG PET and fluid biomarker analysis. The final clinical diagnosis was defined as the diagnosis maintained at the last follow-up, a median of 11 months (Q1-Q3: 7-17 months) after PET imaging. Amyloid status was determined in all 86 patients, based on CSF biomarkers (n=50), amyloid PET (n=5), or the Lumipulse plasma pTau217/Aβ42 ratio (n=31) [17]. Overall, 49 patients were amyloid-positive (CSF 28/50, amyloid PET 1/5, pTau217/Aβ42 ratio 20/31). Among patients with a clinical diagnosis of AD, amyloid positivity was confirmed by CSF (n=26), amyloid PET (n=1), or the pTau-217/Aβ42 ratio (n=16) [17]. One AD subject had a pTau-217/Aβ42 ratio of 0.0042, which is considered indeterminate [18]. This subject was still included as an AD case in the overall cohort but was not considered in AD-specific analyses or comparisons between diagnostic groups.

Approval was obtained from the Ethics Committee Research UZ/KU Leuven through the European Clinical Trials Information System (EU CT number: 2024-514577-22, S66140). The study was conducted according to the latest version of the Declaration of Helsinki and registered on clinicaltrials.gov (NCT05384353). All participants (and their legal guardian if applicable) gave written informed consent prior to study enrollment.

### 2.2 ^18^F-SynVesT-1 PET/MR imaging

PET scans were acquired using a SIGNA PET/MR scanner (GE Healthcare, Waukesha, WI, USA). Simultaneous T1-weighted (plane: sagittal; TE: 3.7ms; TR: 9.5ms; TI: 450ms; flip angle: 12°; receiver bandwidth: 25kHz; NEX: 1; voxel size: 1×1×1mm) and T2-weighted FLAIR (plane: sagittal; TE: 113ms; TR: 6202ms; TI: 1733ms; flip angle: 90°; receiver bandwidth: 25kHz; NEX: 1; voxel size: 1×1×1mm) MRI sequences were acquired.

PET data were reconstructed using a list-mode ordered subset expectation maximization algorithm (LM-OSEM) with point spread function (PSF) resolution modeling, time-of-flight, 112 updates, and a 4 mm Gaussian smoothing filter. The estimated full-width at half-maximum (FWHM) used for partial volume correction (PVC) was 4.8 mm. A data-driven rigid motion correction was applied [19]. PET scans were rigidly co-registered to the T1-weighted MRI in Statistical Parametric Mapping 12 (SPM12; revision 7771; Wellcome Trust Centre for Neuroimaging) in MATLAB R2024a (Natick, USA). Total-intracranial-volume normalized regional volumes (TNRV) were calculated by dividing regional volume by the total-intracranial-volume (TIV). TIV was estimated from the T1-weighted MRI using CAT12.9 [20].

T1-weighted MRI scans were segmented using CAT12.9 (build 2577) in SPM12. White matter hyperintensities on the T2-weighted FLAIR images were segmented by the lesion prediction algorithm (Schmidt, 2017, Chapter 6.1) [21], which was then binarized with a 0.1 threshold. These segmented lesions were removed from gray matter masks and included in white matter masks.

Eighteen volumes of interest (VOIs) were defined based on tissue type (gray matter, white matter, and CSF) maps combined with the Neuromorphometrics atlas (version as incorporated in CAT12.7, Neuromorphometrics, Inc.): orbitofrontal, lateral frontal, medial frontal, lateral parietal, precuneus, lateral temporal, medial temporal, amygdala, hippocampus, entorhinal cortex, temporal polar, occipital, insula, anterior and posterior cingulate, caudate, putamen and thalamus. For cortical VOIs, only the parts containing gray matter were included, whereas for subcortical structures, a combined gray and white matter segmentation was allowed because of the lower accuracy of tissue segmentation in these regions. A lesion-corrected centrum semiovale VOI (LC-CSO) was used as a reference region, as previously described [22].

SUVR_CSO_ parametric images were created for ^18^F-SynVesT-1. Where specified, a partial volume correction (PVC) using a region-based voxelwise method was performed [23].

### 2.3 NULISA

Plasma samples were brought to room temperature and spun down prior to the NULISA assay at 2,200g for 1min. Library generation was conducted on an Alamar ARGO™ HT system using the NULISAseq CNS Disease Panel 120 v2 (Alamar Biosciences, Fremont, CA, USA; REF 801240, Lot 2519607b8) together with the NULISAseq Detection Kit (REF 801120, Lot 2530105), following the manufacturer’s protocol [15]. In preparation for the sequencing run, the DNA content of each library was quantified using a Qubit system. Subsequently, the library was sequenced to 400 million reads deep according to the custom recipe for an AVITI LT provided by Alamar Biosciences (Sequencing Core Facility, University Hospital Bonn). Raw data were processed with the NULISAseq R package (v0.1.0) to generate log2-transformed NULISA Protein Quantification (NPQ) values [15].

### 2.4 Statistical Analysis

Statistical analyses were performed in R version 4.5.1 (R Foundation for Statistical Computing, Vienna, Austria), except for voxelwise regression analyses, which were performed in SPM12.

For each plasma protein, Spearman rank correlations were calculated between its NPQ value and age, CDR-SB score, or MMSE score. NPQ values for each protein were also compared between male and female participants using Wilcoxon rank-sum tests. Benjamini–Hochberg FDR correction was applied across proteins. These analyses were performed separately in the AD subgroup and the full cohort.

NPQ values are reported per diagnostic group as median (interquartile range) and compared per protein across the AD, FTD, and NoND groups (the DLB group was not included in the group comparisons because of its limited size, n=5), using the Kruskal-Wallis test, and the Benjamini–Hochberg false discovery rate (FDR) correction was applied across analyzed proteins. For proteins with an overall FDR-adjusted *p*<0.05, pairwise post hoc comparisons were performed using Dunn’s test, with FDR adjustment across the three pairwise comparisons for each protein. Analyses were performed using the stats and ‘rstatix’ packages.

### 2.5 Factor Analysis

Factor analysis was performed on the standardized NPQ values using Minimum Residual (MinRes) extraction, followed by oblique rotation to account for the existing intercorrelations among biomarkers. Because the number of proteins exceeded the number of participants, the factor analysis was treated as exploratory data reduction. Proteins were classified based on their absolute pattern loadings as primary contributors (|loading| ≥0.70) or secondary contributors (|loading| ≥0.50 and <0.70), representing strong and moderate contributions to each factor, respectively; that is, the factor accounts for approximately half or more of the variance of a primary contributor (squared loading ≥0.49) and for one quarter to one half of the variance of a secondary contributor. This categorization improved the interpretability of the factor structure and allowed us to test whether imaging associations were driven by strong, moderate, or both types of contributors. Participant-level primary and secondary loading-weighted composite scores were calculated for each factor by summing the selected proteins’ z-scored NPQ values multiplied by their corresponding loadings. Loading-weighted composite scores were used instead of regression-based factor scores, since the latter require inversion of the protein correlation matrix, which is unreliable when proteins outnumber participants [24,25]. In each composite score, every protein contributes in proportion to its loading. These scores were used as dimension-reduced biomarker variables in subsequent analyses. Before factor analysis, protein NPQ values were z-scored across participants by subtracting the mean and dividing by the standard deviation for each protein. Parallel analysis was performed using the ‘psych’ package to determine the number of factors retained for dimensionality reduction. Seven factors were retained based on MinRes extraction eigenvalues exceeding those from random data. The individual and cumulative variance explained by the retained factors was plotted to summarize the amount of biomarker variance captured by the reduced factor solution (Figure S1 and Figure S2). Figure S2 shows the variance explained after oblique rotation, which distributes variance more evenly across factors than the unrotated eigenvalues shown in Figure S1.

### 2.6 Voxelwise regression and VOI analyses

Voxelwise and VOI analyses were used as complementary approaches. The data-driven voxelwise analyses can detect associations independent of predefined anatomical boundaries, whereas the VOI analyses improve sensitivity to more diffuse, regionally distributed effects.

Age- and sex-adjusted voxelwise regression analyses were performed to assess associations of PVC-corrected ^18^F-SynVesT-1 SUVR_CSO_ images with the primary and secondary loading-weighted composite scores. Analyses were performed within the AD subgroup and in the full cohort. The AD-subgroup analyses thus served as within-group analyses. Only for composite scores that showed a significant cluster in this whole-brain analysis, whole-brain voxelwise regressions were subsequently performed for each protein contributing to that score. Voxelwise statistical significance was assessed within a whole-brain gray matter mask using a cluster-level family-wise error (FWE)-corrected threshold of *p*_FWE_<0.05, based on an initial voxel-level threshold of *p*_uncorrected_<0.005. For each significant cluster, the cluster extent (k_E_), defined as the number of contiguous voxels within the cluster, and the peak T value, defined as the highest T statistic within that cluster, were reported.

Mean SUVR_CSO_ values were extracted from each biomarker-specific cluster. The relationships between extracted SUVR_CSO_ values and the corresponding plasma biomarkers were visualized with scatter plots to illustrate the direction and spread of the associations. Inference was based on the cluster-level FWE-corrected voxelwise test and on the predefined VOI analyses.

VOI analyses between plasma NPQ values and regional ^18^F-SynVesT-1 SUVR_CSO_ measurements were carried out for both the AD subgroup (as this was our largest subgroup) and the entire cohort, with stratification by primary and secondary protein panels upon factor analysis. Partial Spearman correlations, adjusted for age and sex, were calculated for each plasma biomarker-VOI pair using rank residualization. The correlation coefficient was presented as Spearman’s rho. FDR correction was applied for each biomarker across the VOIs examined. Sensitivity analyses using non-PVC images were performed to assess the robustness of the associations without adjustment for the effects of regional atrophy. Heatmaps illustrated the regional association patterns for primary and secondary proteins in the AD subgroup and full cohort following FDR correction. Additional analyses examined associations between plasma NPQ values and corrected regional volumes to explore whether the findings could be related to regional atrophy. Results were presented as heatmaps.

## 3 Results

The demographic characteristics of the study cohort are shown in Table 1. The cohort included 86 participants: 44 (51%) with AD, 12 (14%) with FTD, 5 (6%) with DLB, and 25 (29%) with non-neurodegenerative disease (NoND). Age and sex were comparable across diagnostic groups, while MMSE and CDR-SB scores differed significantly (*p* = 0.005 and *p* = 0.040, respectively).

**Table 1.** Demographic and clinical characteristics of the study population.

| **Characteristic** | **All<br>(n = 86)** | **AD<br>(n = 44)** | **FTD<br>(n = 12)** | **DLB<br>(n = 5)** | **NoND<br>(n = 25)** | ***p*-value** |
|---|---|---|---|---|---|---|
| Participants, n (%) | 86 (100) | 44 (51) | 12 (14) | 5 (6) | 25 (29) | – |
| Age, years, median [Q1–Q3] | 70.5 [64–77] | 74 [66–78] | 68 [65–71] | 73 [70–74] | 64 [59–74] | 0.068 |
| Sex, female, n (%) | 40 (47) | 23 (52) | 5 (42) | 2 (40) | 10 (40) | 0.785 |
| MMSE score, median [Q1–Q3] | 25 [22–27] | 23.5 [21–26] | 25.5 [23–26] | 25 [22–28] | 27 [25–29] | 0.005 |
| CDR-SB score, median [Q1–Q3] | 3.5 [2.5–5.88] | 3.5 [3–6] | 5 [3.75–6] | 3.5 [3.5–9] | 2.5 [1.5–4] | 0.040 |

Continuous variables are presented as median [Q1–Q3] and were compared using the Kruskal–Wallis test. Sex is presented as n (%) and was compared using Fisher’s exact test. One participant with AD and an indeterminate plasma pTau-217/Aβ42 ratio was included in the descriptive statistics but excluded from the group comparisons.
*Abbreviations:* AD, Alzheimer’s disease; CDR-SB, Clinical Dementia Rating–Sum of Boxes; DLB, dementia with Lewy bodies; FTD, frontotemporal dementia; MMSE, Mini-Mental State Examination; NoND, non-neurodegenerative disease; Q1–Q3, first to third quartile.

There were significant differences in NPQ protein levels among the AD, FTD, and NoND groups (Figure S3). Because of the limited sample of DLB patients (n=5), this group was excluded from the diagnostic group comparisons and is not shown in Figure S3. NPQ levels of all phosphorylated Tau biomarkers (BD-pTau-181, pTau-181, BD-pTau-217, pTau-217, BD-pTau-231, and pTau-231) were higher in AD than in both FTD and NoND (all Kruskal–Wallis *p* < 0.001; Figure S3A–F). BD-MAPT, MAPT, and GFAP levels were also higher in AD than in both FTD and NoND (Kruskal–Wallis *p* < 0.01 for BD-MAPT and GFAP; *p* < 0.05 for MAPT; Figure S3G–I). NEFL levels were higher in both AD and FTD than in NoND (Kruskal–Wallis *p* < 0.05; Figure S3).

Parallel analysis supported the retention of seven factors (Figure S1). For Factors 1 through 7, the eigenvalues obtained from the observed NPQ data exceeded the corresponding eigenvalues generated from random data; this criterion was not met for subsequent factors. Together, the seven factors explained 46.4% of the total variance. The individual proportions of variance explained were 10.6%, 7.2%, 6.5%, 6.4%, 5.6%, 5.5%, and 4.6% for Factors 1 through 7, respectively (Figure S2).

The factors showed partly distinct protein profiles. Factor 1 was dominated by intracellular metabolic-related (ARSA, MDH1, GOT1, PGK1, HBA1, and ENO2), redox-related (SOD1 and PRDX6), and synuclein-related proteins (PARK7; total, phosphorylated, and oligomeric α-synuclein (SNCA); and β-synuclein (SNCB)). Full protein names are provided in Supplementary Table S1. Factor 2 grouped pTau-181, pTau-217, pTau-231, and their brain-derived variants together with MAPT, BD-MAPT, and GFAP, consistent with an AD-related Tau and astroglial profile. Factor 3 combined vascular (TEK), neuronal (ACHE, VSNL1, and BACE1), and inflammatory (CX3CL1 and IL15) markers. Factor 4 comprised synaptic- or neurotrophic-related proteins (NRGN, BDNF, HTT, and FGF2) and immune mediators (IL7, CD40LG, and IL1B). Factor 5 grouped proteins related to synaptic function and plasticity (NPTXR and TAFA5), amyloid processing (KLK6, Aβ38, Aβ40, Aβ42), and intracellular lipid transport (FABP3). Factor 6 comprised the cytokine and immune markers CXCL10, IFNG, TNF, and IL13. Factor 7 represented a mixed profile comprising REST, IL16, S100A12, and PSEN1. The primary and secondary contributors and their corresponding loadings are presented in Figure 1.

**Figure 1.**
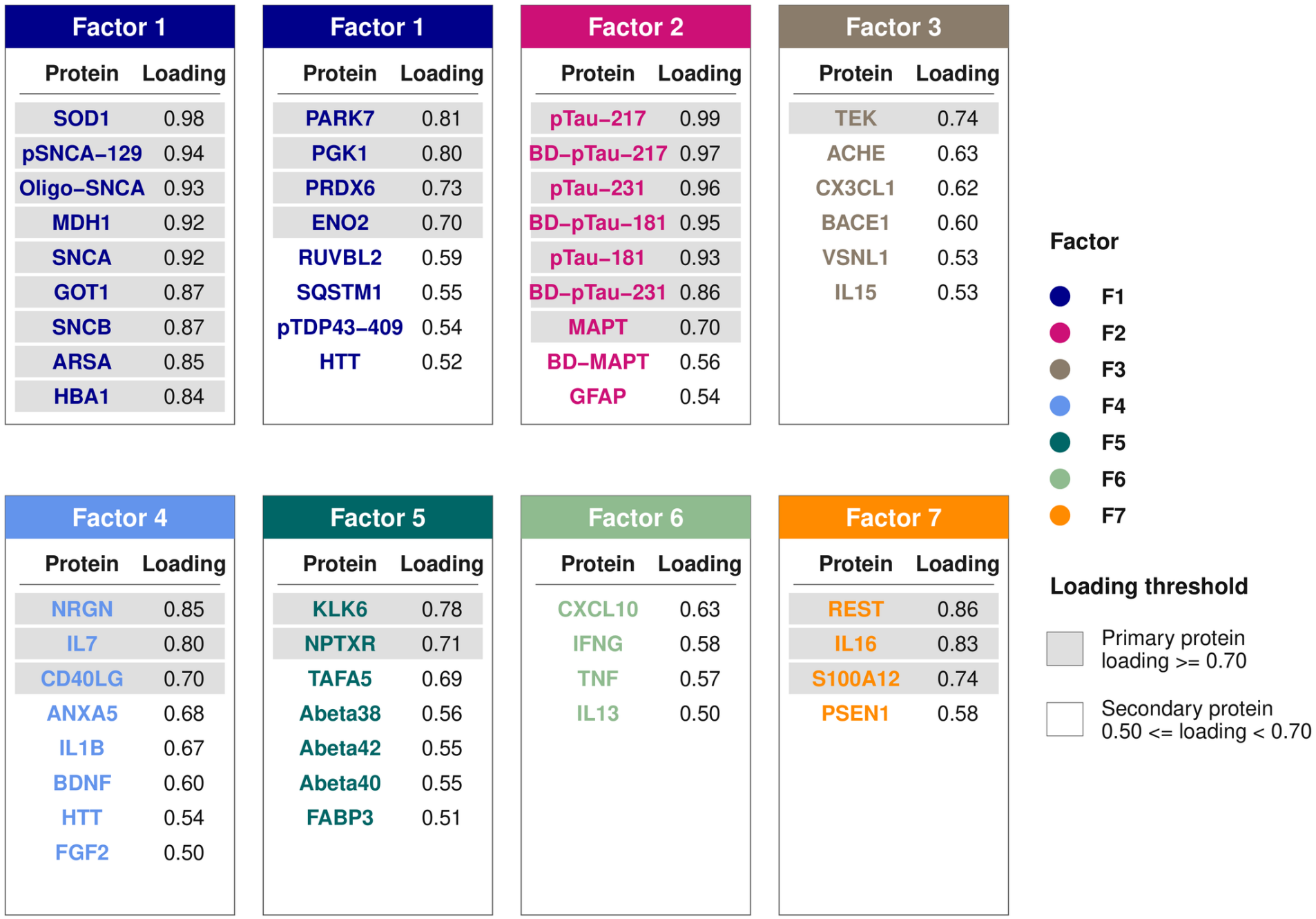
Protein loadings across the seven retained factors. Factor loadings for the individual plasma proteins included in each of the seven factors are shown. Gray-shaded cells indicate proteins with an absolute factor loading ≥0.70, classified as primary contributors to the corresponding factor. Proteins with absolute loadings ≥0.50 and <0.70 were classified as secondary contributors. Factor analysis was performed on standardized nucleic acid-linked immuno-sandwich assay (NULISA) Protein Quantification (NPQ) values using Minimum Residual extraction with oblique rotation. Full protein names are provided in Table S1 in the supplementary information.

Associations between protein levels and age, sex, MMSE, and CDR-SB were examined separately for the primary and secondary protein groups. Within AD, no associations were found with the primary proteins. Among the secondary proteins, older age was associated with higher levels of GFAP, Aβ40, CXCL10, and TNF, whereas lower MMSE scores were associated with higher levels of BD-MAPT, GFAP, and IL15 (Figure S4). In the full cohort, older age was associated with higher levels of all six pTau species, MAPT, SOD1, HBA1, PARK7, REST, and IL16. Lower MMSE scores were associated with higher levels of all six pTau species and MAPT. Among the secondary proteins, older age was associated with higher levels of SQSTM1, BD-MAPT, GFAP, IL15, TAFA5, Aβ38, Aβ40, FABP3, CXCL10, and TNF, whereas lower MMSE scores were associated with higher BD-MAPT and GFAP levels (Figure S5). There were no significant associations with sex or CDR-SB.

Voxelwise regression analyses revealed clusters where lower ^18^F-SynVesT-1 SUVR_CSO_ correlates with higher loading-weighted composite scores in both the AD subgroup and the full cohort (Figure 2). For Factor 2-Primary, in both the AD subgroup and the full cohort, there were associations with ^18^F-SynVesT-1 SUVR_CSO_ in the bilateral posterior parietotemporal cortex (combined cluster extent k_E_=9417 and k_E_=18011, respectively), peaking at the angular gyrus (peak T=5.78 and T=5.51, respectively) (Figure 2A and 2D). Factor 2-Secondary correlated in the full cohort with ^18^F-SynVesT-1 SUVR_CSO_ in a more limited region (k_E_=5010, peak T=5.58) in the left parietotemporal cortex (Figure 2E). Factor 5 showed correlations in the AD subgroup only. Factor 5-Primary correlated with ^18^F-SynVesT-1 SUVR_CSO_ in the left anteromedial temporal cortex, peaking in the rhinal cortex (k_E_=1819, peak T=4.65), while associations for Factor 5-Secondary were additionally present in the anterior cingulate and medial orbitofrontal regions (Figure 2B–C).

**Figure 2.**
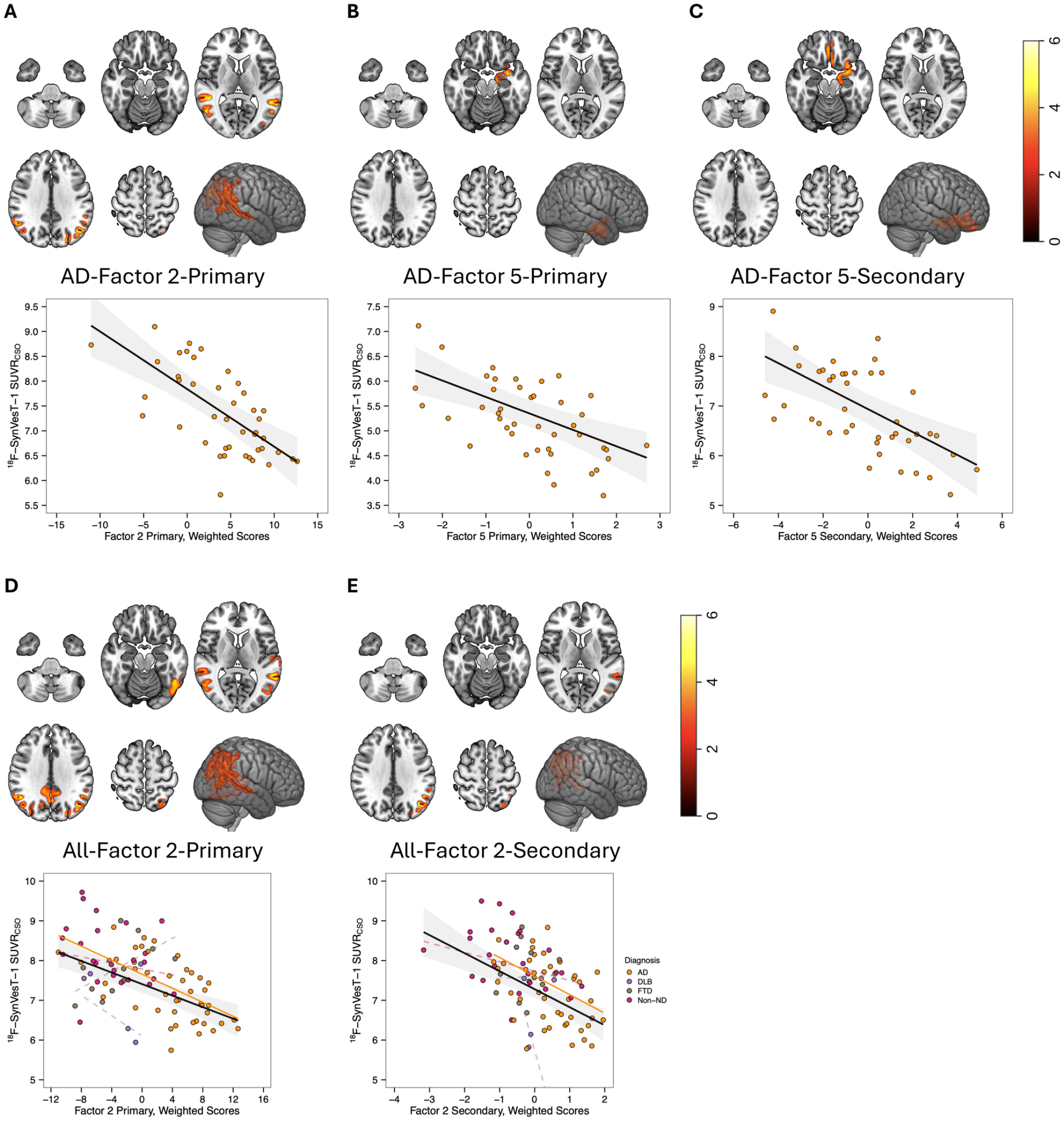
Associations between loading-weighted composite scores and partial-volume-corrected ^18^F-SynVesT-1 SUVR_CSO_. Panels show results for (A) Factor 2 primary, (B) Factor 5 primary, and (C) Factor 5 secondary scores in AD, and (D) Factor 2 primary and (E) Factor 2 secondary scores in the full cohort. Analyses were corrected for age and sex. Parametric T maps within significant clusters are shown; color bars indicate T values. Additionally, scatter plots visualize individual mean values within the significant cluster against the composite score, to illustrate the direction of the association. In the full-cohort panels, the black regression line represents the full cohort and colored lines the individual diagnostic groups, with solid lines indicating significant and dashed lines non-significant associations.

Among the individual primary contributors to Factor 2, all pTau species and their brain-derived variants showed a consistent correlation with lower ^18^F-SynVesT-1 SUVR_CSO_ in both the AD subgroup and the full cohort. Clusters significantly correlating with pTau-181, pTau-217, pTau-231, and their BD variants were found across parietotemporal and occipital regions, with the angular region appearing as the most consistently affected area (Figure 3 and Figure S6). Overall, the correlations were strongest when performing the analysis in the AD subgroup only. Here, the largest cluster was found for BD-pTau-217 (k_E_=6733, peak T=6.63), while pTau-231 had the smallest (k_E_=2268, peak T=5.20). VOI-wise analysis only showed significant correlations when no PVC was applied (Figures S7 and S8). Without PVC, pTau-217, BD-pTau-217, but especially BD-pTau-181, showed significant correlations with ^18^F-SynVesT-1 SUVR_CSO_ in the lateral parietal cortex, precuneus, posterior cingulate, and lateral temporal cortex, with the strongest association observed in the posterior cingulate (rho=-0.485, *p*<0.01). In the full cohort, more limited correlations were found for pTau-217 (parietal cortex and posterior cingulate) and only in the posterior cingulate for BD-pTau-181 (Figures S9 and S10).

**Figure 3.**
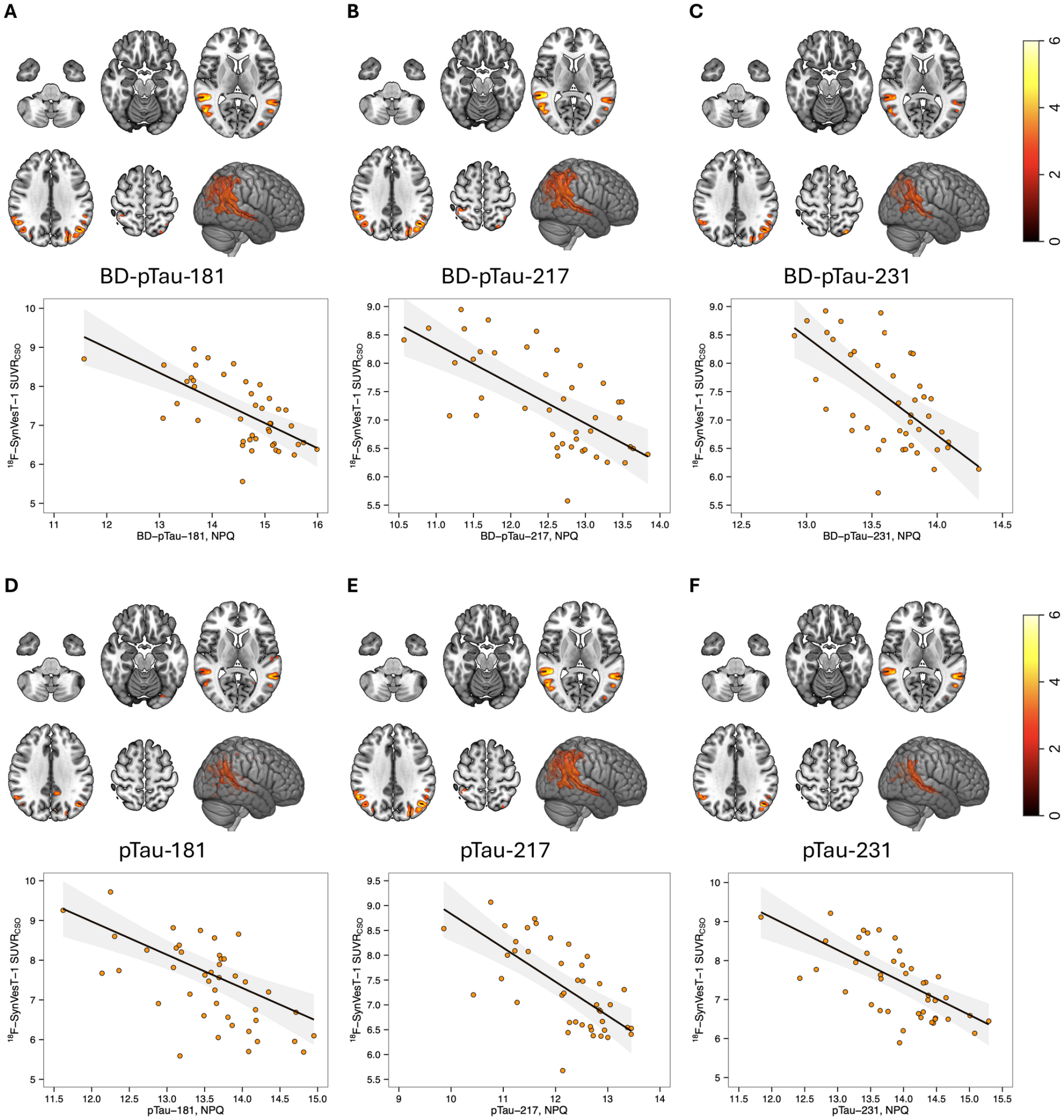
Associations between pTau measures and partial-volume-corrected ^18^F-SynVesT-1 SUVR_CSO_ in the AD subgroup. Panels show results for (A) BD-pTau-181, (B) BD-pTau-217, (C) BD-pTau-231, (D) pTau-181, (E) pTau-217, and (F) pTau-231. Analyses were corrected for age and sex. Parametric T maps within significant clusters are shown; color bars indicate T values. Additionally, scatter plots visualize individual mean values within the significant cluster against the pTau NPQ value.

Beyond all pTau species and their brain-derived variants, significant association clusters with ^18^F-SynVesT-1 SUVR_CSO_ were observed for MAPT (Factor 2-Primary) and GFAP (Factor 2-Secondary) in the full cohort (Figure 4). MAPT was associated with a left-sided parietotemporal cluster that also involved the posterior insular cortex (k_E_=3421, peak T=5.13), whereas GFAP again showed significant bilateral parietotemporal clusters (k_E_=4876, peak T=5.72; Figure 4). However, VOI-based analysis did not confirm these findings (Figures S9-12).

**Figure 4.**
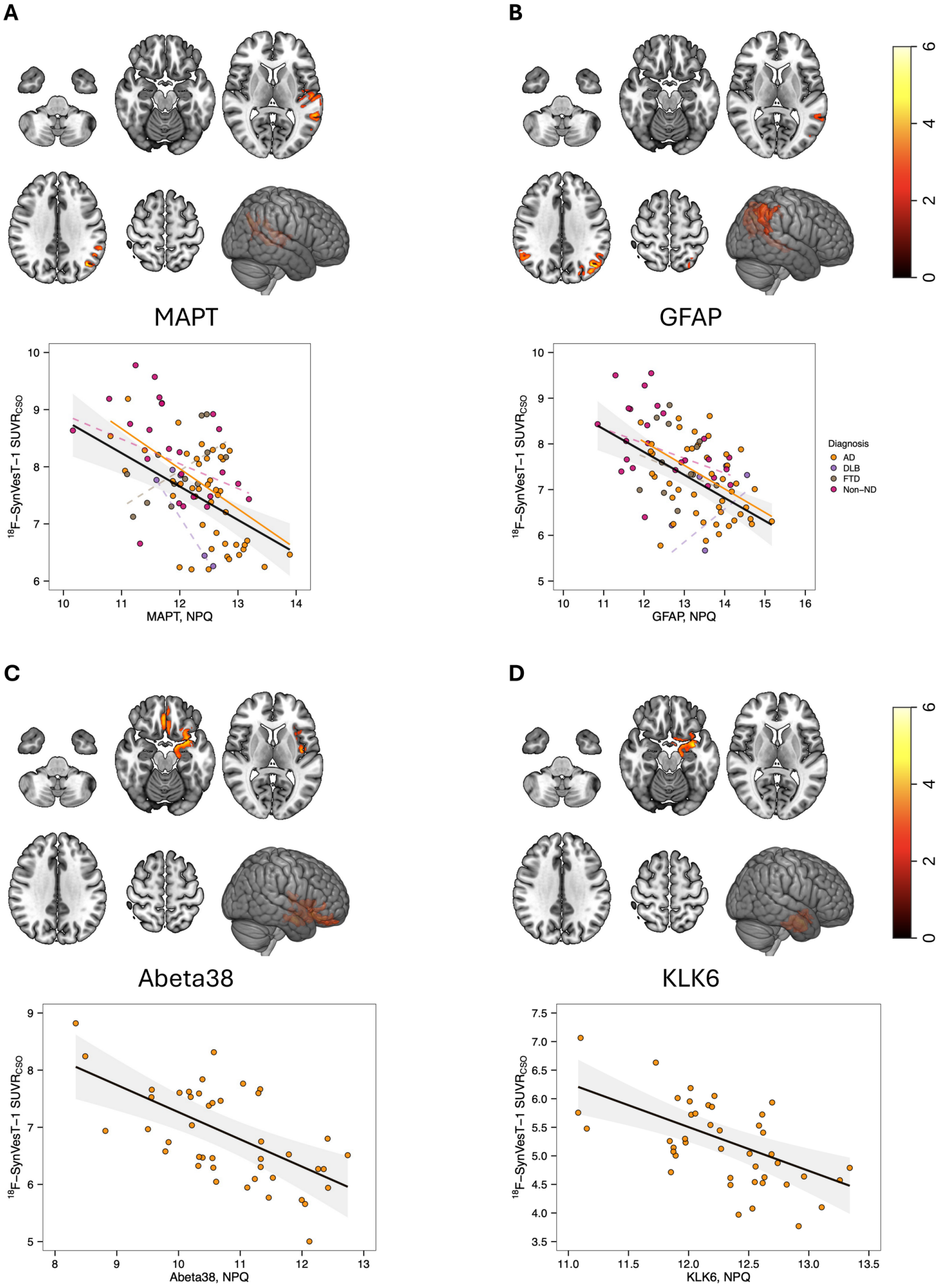
Associations between plasma biomarkers and partial-volume-corrected ^18^F-SynVesT-1 SUVR_CSO_ in the AD subgroup (Aβ38, KLK6) and the full cohort (MAPT, GFAP). Panels show results for (A) MAPT and (B) GFAP in the full cohort, and (C) Aβ38 and (D) KLK6 in the AD subgroup. MAPT and GFAP contributed to Factor 2, whereas KLK6 and Aβ38 were primary and secondary contributors to Factor 5, respectively. Analyses were corrected for age and sex. Parametric T maps within significant clusters are shown; color bars indicate T values. Additionally, scatter plots visualize individual mean values within the significant cluster against the biomarker’s NPQ value. No correlation statistics are shown, as these values were extracted from clusters defined by the same analysis. In the full-cohort panels, the black regression line represents the full cohort and colored lines the individual diagnostic groups, with solid lines indicating significant and dashed lines non-significant associations.

Significant clusters were also found for KLK6 (Factor 5-Primary) and Aβ38 (Factor 5-Secondary) in the AD subgroup. For KLK6, the significant cluster was almost identical to the one identified by the overlying Factor 5-Primary, with a slightly larger k_E_ of 2393 and peak T of 5.43. Also, the VOI-based analysis revealed a significant association with the entorhinal cortex, even after correction for PVC (rho=-0.472, *p*<0.05; Figure S7 and S8). The cluster identified by Aβ38 was almost identical to Factor 5-Secondary, although slightly larger, also involving the anterior insula (k_E_=2955, peak T=4.69). In the VOI-based analysis, not Aβ38, but Aβ40 showed a significant negative correlation with the anterior cingulum with PVC (rho=-0.451, *p*<0.05; Figure S13-14).

Lastly, VOI-based analysis also revealed widespread negative correlations between IFNG (Factor 6-Secondary) and ^18^F-SynVesT-1 SUVR_CSO_. Without PVC, associations were found in the orbitofrontal cortex, hippocampus, anterior cingulate, insula, and amygdala (Figure S14). All of these remained significant after PVC, with additional associations in the medial and lateral frontal, occipital, and lateral temporal cortex (Figure S13).

Regional volume association heatmaps revealed mostly negative associations between pTau NPQ levels and regional brain volumes. Within the AD subgroup, higher BD-pTau-181, pTau-217, and BD-pTau-217 NPQ levels associated with lower brain volumes involving parts of the frontal, parietal, and temporal cortex. Furthermore, higher TEK levels were associated with reduced medial frontal volume (Figure S15). Among the secondary proteins, higher GFAP NPQ levels associated with lower orbitofrontal, occipital, and medial temporal volumes, while higher CX3CL1 levels were associated with lower medial frontal volume (Figure S16). In the full cohort, the regional volume associations with pTau species were more extensive than in the AD subcohort alone. All pTau species and their brain-derived variants were associated with widespread brain volume reductions. This also included the entorhinal cortex and amygdala for BD-pTau-181, (BD-)pTau-217 and BD-pTau-231, as well as the hippocampus for BD-pTau-181 and pTau-217 (Figure S17). Of the secondary proteins, GFAP again negatively correlated with volumes of various VOIs, although regionally distinct from those found in the AD subcohort only (parietal cortex, hippocampus, posterior cingulate and thalamus) (Figure S18).

## 4 Discussion

In this study, we combined the high-sensitivity NULISA-based plasma proteomic profiling with SV2A PET imaging in 86 individuals with cognitive decline. Two proteomic factors showed consistent regional relationships with the SV2A PET signal: an AD-related factor dominated by pTau species, MAPT, and GFAP (Factor 2), and a factor comprising KLK6, NPTXR, TAFA5, all Aβ isoforms, and FABP3 (Factor 5). At the individual-protein level, all measured pTau species and their brain-derived variants were inversely associated with SV2A PET signal in AD, with additional associations for KLK6 and Aβ38. MAPT and GFAP were associated with SV2A PET in the full cohort, while IFNG showed widespread inverse associations in VOI analyses in AD. Collectively, these findings position selected plasma proteins as indicators of regional synaptic pathology.

The diagnostic-group differences provide an important context for interpreting these imaging associations. Plasma pTau-181, pTau-217, pTau-231, their brain-derived variants, MAPT, brain-derived MAPT, and GFAP were higher in AD than in FTD and NoND, whereas NEFL was increased in both AD and FTD relative to NoND [26–28]. This pattern is consistent with the established relationship of plasma pTau with amyloid-positive AD, while GFAP reflects astrocytic activation and NEFL captures neuroaxonal injury across multiple neurodegenerative disorders [29,30]. Combining disease-specific markers (pTau) with markers of shared processes (GFAP, NEFL) may therefore help distinguish underlying pathologies and aid the interpretation of non-specific markers of synaptic loss. However, the diagnostic value of such marker combinations was not formally evaluated in this study.

The seven factors reflected a mix of disease-specific signal, shared cellular compartments, and pre-analytical or technical variance. Factor 1 contained various proteins enriched in erythrocytes (SOD1, MDH1, GOT1, ARSA, HBA1, α-synuclein), which could point to a hemolysis-driven factor rather than a specific disease process [31]. Factor 5 aggregated proteins linked to synaptic function and amyloid processing (e.g. KLK6, TAFA5, Aβ species) that are present in the extracellular space under normal conditions. While Factor 6 contained a cytokine/immune-activation signature (CXCL10, IFNG, TNF, IL13), the remaining Factors 3, 4, and 7 did not share a single clear unifying biology. Given this mix of biological and technical sources of shared variance, factor-level associations were interpreted alongside the individual proteins driving them. Factor 2 showed the strongest inverse associations with ^18^F-SynVesT-1 SUVR_CSO_ in the lateral parietotemporal cortex and precuneus, overlapping with posterior association networks commonly affected in AD [9,32,33]. Within Factor 2, all pTau species and their brain-derived variants showed inverse associations and the largest individual effects, in line with previous literature [34,35], most consistently for pTau-217 and BD-pTau-217, reaffirming its leading position as a blood-based marker of AD pathophysiology. Accordingly, the prominent Factor 2 association, driven largely by the pTau measures, likely reflects an AD-related pathology rather than a synapse-specific blood signal in isolation.

Beyond pTau, GFAP, a secondary contributor to Factor 2, was also associated with lower regional SV2A binding in the voxelwise full-cohort analysis and with lower regional volumes. This pattern is consistent with our previous findings in older adults without dementia, in whom plasma GFAP was associated with lower SV2A binding, partly mediated by gray-matter volume [12]. GFAP may therefore reflect astrocytic reactivity associated with synaptic alterations, with part of this relationship also reflecting structural neurodegeneration. In contrast, TEK and CX3CL1, primary and secondary contributors to Factor 3, respectively, were associated with lower medial frontal volume in AD but not with SV2A binding, suggesting structural rather than synaptic changes.

The primary signal within Factor 5 (driven by KLK6) localized to the anteromedial temporal cortex and peaked in the rhinal cortex. This represents one of the earliest sites of neurofibrillary pathology and a region where SV2A loss has been demonstrated consistently in AD [8,9,36]. It is also a region associated with limbic-predominant age-related TAR DNA-binding protein 43 (TDP-43) encephalopathy (LATE), which frequently coexists with AD [37]. KLK6 is a serine protease highly expressed in the central nervous system (CNS) [38]. In our study, plasma KLK6 did not differ between the AD and NoND groups, but higher plasma KLK6 was associated with lower ¹⁸F-SynVesT-1 SUVR_CSO_ within the AD subgroup, which is compatible with the higher concentrations reported in more advanced AD [39]. Moreover, *in vitro* work has shown that KLK6 can proteolyze amyloid precursor protein (APP) [40], and a clinical study reported associations between KLK6 and Aβ40 [39]. The coexistence of KLK6, Aβ38, and Aβ40 signals in Factor 5 is therefore consistent with a broader relationship between APP/Aβ processing and synaptic vulnerability [41]. Yet higher plasma levels of NPTXR, KLK6, TAFA5 (all factor 5) and also BDNF (factor 4) have been associated with lower incident AD risk [42], underscoring that associations with AD risk or amyloidosis need not translate into similar associations with synaptic density.

Within the same factor, Aβ species, especially Aβ38, were negatively associated with SV2A binding in the anteromedial temporal, anterior cingulate, medial orbitofrontal, and insular cortices. Aβ38, Aβ40, and Aβ42 are distinct γ-secretase cleavage products of APP [43]. Unlike the plasma Aβ42/Aβ40 ratio, which reflects cerebral amyloidosis, absolute plasma levels of individual Aβ species are also shaped by peripheral sources, such as platelets, and by hepatic and renal clearance [44]. The co-loading of all Aβ isoforms with KLK6 suggests that this signal reflects APP processing more broadly rather than amyloid plaque burden. In contrast to our finding, higher CSF Aβ38 has been associated with slower AD-related cognitive decline [45]. This discrepancy may reflect differences between CSF and plasma Aβ, as well as the relative (NPQ) rather than absolute quantification used here, and the Aβ38 finding should therefore be considered exploratory. Replication using absolute concentrations, established plasma Aβ ratios, and amyloid PET will be required to determine whether these signals are independent of cerebral amyloidosis.

Most synaptic proteins in the panel loaded on Factors 1 and 5. However, apart from the contribution of NPTXR to the Factor 5-Primary score, none of them showed an individual association with SV2A binding, despite growing evidence supporting their relevance as fluid biomarkers of synaptic and AD-related processes [11,13,14]. These comprised β-synuclein and α-synuclein, including its oligomeric and serine-129-phosphorylated forms (Factor 1), neuronal pentraxin receptor (Factor 5), visinin-like protein 1 (Factor 3), and neurogranin (Factor 4). These discrepancies may reflect differences in the biological processes captured by fluid biomarkers and SV2A PET, as well as blood-specific limitations, such as peripheral contributions to neurogranin [46], hemolysis-related variation in α-synuclein [47], and weak blood-CSF correspondence for visinin-like protein 1 [48]. Beyond Factors 2 and 5, IFNG, a secondary contributor to Factor 6, showed a broad inverse VOI-level association with SV2A binding in AD, spanning cortical and limbic regions, with several associations persisting without PVC. This regional pattern raises the possibility that immune activation is related to synaptic alterations in AD. Mechanistically, IFNG itself has been shown to differentially affect AD-associated pathology in transgenic mouse models, increasing microglial activation and amyloid burden while decreasing tau pathology and promoting neurogenesis, highlighting a complex, context-dependent role in neurodegeneration [49]. Furthermore, experimental evidence shows that IFNG can induce dendritic retraction and inhibit synapse formation [50].

These findings have potential implications for biomarker development. SV2A PET provides regional information that cannot be reproduced by a single plasma measurement, but its cost and limited availability constrain broad deployment [6]. A blood panel could therefore serve a complementary role by identifying individuals with a higher probability of synaptic pathology due to neurodegeneration, thereby enabling pre-selection of research participants for SV2A PET studies, reducing the number of scans without informative findings, and allowing repeated monitoring between imaging visits. Our data suggest that such a plasma-based panel may need to combine disease-specific markers such as pTau-217 with markers of astrocytic (GFAP), axonal (MAPT), amyloid-processing (KLK6, Aβ), and immune biology (IFNG), rather than rely exclusively on synaptic proteins. However, prediction and clinical utility were not tested here, and the present results should not be interpreted as establishing thresholds for individual-level disease differential diagnosis/classification or as supporting replacement of SV2A PET.

Several limitations warrant consideration. First, the cohort consisted predominantly of AD patients (51%), while the FTD and DLB groups were small and/or clinically heterogeneous. Additionally, diagnoses were established clinically, mostly complemented with amyloid biomarkers, but without neuropathological confirmation. An important caveat applies to the interpretation of shared signatures in a clinically defined cohort, as mixed pathology is the rule rather than the exception in older adults [51]. Second, the cohort design was cross-sectional. We cannot determine whether the plasma signatures identified here predict subsequent change in synaptic density. Third, although PVC and complementary regional-volume analyses were performed, residual effects of atrophy cannot be excluded. Fourth, plasma proteins differ in CNS specificity and susceptibility to peripheral and pre-analytical influences, and NULISA NPQ values are relative rather than absolute concentrations. Fifth, the number of proteins and imaging comparisons creates a risk of residual false-positive findings despite correction procedures.

## 5 Conclusions

In 86 individuals with cognitive decline, we related NULISA-based plasma proteomic profiles to regional synaptic density measured with ^18^F-SynVesT-1 SV2A PET. Higher plasma pTau species were associated with lower SV2A binding in posterior parietotemporal cortex. Because these markers also separated AD from non-AD patients, this signal most likely reflects AD pathology rather than a synapse-specific blood signature. Associations for GFAP and MAPT were confined to the full cohort and to the voxelwise analysis. Preliminary associations for KLK6 (left anteromedial temporal cortex) and Aβ38 (limbic and orbitofrontal regions) were observed in AD only and require replication. Most synaptic proteins, including neurogranin, visinin-like protein 1, and the synucleins, showed no individual association with SV2A binding. Longitudinal, multicenter studies with absolute plasma measures are needed to further validate these findings.

## Acknowledgments

We thank all participants and their caregivers for their contribution to this study. We thank Dr. Stefanie Heilmann-Heimbach for their sequencing support (NGS Core Facility, University Hospital Bonn, Germany).

## Author contributions

Soha Alali, Charles Carron, Koen Van Laere, and Koen Poesen contributed to the study conception and design. Koen Van Laere and Koen Poesen supervised the study and acquired funding. Charles Carron, Rik Vandenberghe, and Mathieu Vandenbulcke performed patient recruitment and follow-up. Amirhossein Ghodrati, Marie Rüthing, Gunther Hartmann, and Susanne V. Schmidt performed the NULISA sample analysis. Soha Alali and Charles Carron performed data processing and analysis. Soha Alali performed the statistical analyses. Soha Alali, Charles Carron, Koen Van Laere, and Koen Poesen interpreted the data. Soha Alali and Charles Carron wrote the first draft of the manuscript. All authors commented on previous versions of the manuscript and read and approved the final manuscript.

## Data availability

The datasets generated and/or analyzed during the current study are available from the corresponding author on reasonable request.

## Consent Statement

All participants (and their legal guardian, if applicable) provided written informed consent prior to study enrollment. The study was approved by the Ethics Committee Research UZ/KU Leuven (EU CT number 2024-514577-22; S66140) and was conducted in accordance with the latest version of the Declaration of Helsinki.

