## Supplementary Material for "NULISA-Based Plasma Proteomic Signatures of Regional Synaptic Loss in Alzheimer’s Disease and Cognitive Decline"

Email: koen.poesen@uzleuven.be


**Table S1** Full names of the NULISA proteins referred to in the main text and figures. Abbreviations are listed in alphabetical order. Protein names follow the NULISAseq CNS Disease Panel 120 v2 nomenclature. BD-, brain-derived; NULISA, nucleic acid-linked immuno-sandwich assay.

| Abbreviation | Full protein name |
| --- | --- |
| Aβ38 | Amyloid-β peptide 38 |
| Aβ40 | Amyloid-β peptide 40 |
| Aβ42 | Amyloid-β peptide 42 |
| ACHE | Acetylcholinesterase |
| ANXA5 | Annexin A5 |
| ARSA | Arylsulfatase A |
| BACE1 | β-Site amyloid precursor protein cleaving enzyme 1 |
| BD-MAPT | Brain-derived microtubule-associated protein tau |
| BD-pTau-181 | Brain-derived tau phosphorylated at threonine 181 |
| BD-pTau-217 | Brain-derived tau phosphorylated at threonine 217 |
| BD-pTau-231 | Brain-derived tau phosphorylated at threonine 231 |
| BDNF | Brain-derived neurotrophic factor |
| CD40LG | CD40 ligand |
| CX3CL1 | C-X3-C motif chemokine ligand 1 (fractalkine) |
| CXCL10 | C-X-C motif chemokine ligand 10 (IP-10) |
| ENO2 | Enolase 2 (neuron-specific enolase) |
| FABP3 | Fatty acid-binding protein 3 |
| FGF2 | Fibroblast growth factor 2 |
| GFAP | Glial fibrillary acidic protein |

| Abbreviation | Full protein name |
| --- | --- |
| GOT1 | Glutamic-oxaloacetic transaminase 1 |
| HBA1 | Hemoglobin subunit alpha 1 |
| HTT | Huntingtin |
| IFNG | Interferon gamma |
| IL1B | Interleukin 1 beta |
| IL7 | Interleukin 7 |
| IL13 | Interleukin 13 |
| IL15 | Interleukin 15 |
| IL16 | Interleukin 16 |
| KLK6 | Kallikrein-related peptidase 6 |
| MAPT | Microtubule-associated protein tau |
| MDH1 | Malate dehydrogenase 1 |
| NEFL | Neurofilament light chain |
| NPTXR | Neuronal pentraxin receptor |
| NRGN | Neurogranin |
| Oligo-SNCA | Oligomeric α-synuclein |
| PARK7 | Parkinsonism-associated deglycase (DJ-1) |
| PGK1 | Phosphoglycerate kinase 1 |
| PRDX6 | Peroxiredoxin 6 |
| PSEN1 | Presenilin 1 |
| pSNCA-129 | α-Synuclein phosphorylated at serine 129 |
| pTau-181 | Tau phosphorylated at threonine 181 |
| pTau-217 | Tau phosphorylated at threonine 217 |
| pTau-231 | Tau phosphorylated at threonine 231 |
| pTDP43-409 | TAR DNA-binding protein 43 phosphorylated at serine 409 |
| REST | RE1-silencing transcription factor |
| RUVBL2 | RuvB-like AAA ATPase 2 |
| S100A12 | S100 calcium-binding protein A12 |
| SNCA | α-Synuclein (total) |
| SNCB | β-Synuclein |
| SOD1 | Superoxide dismutase 1 |
| SQSTM1 | Sequestosome 1 (p62) |
| TAFA5 | TAFA chemokine-like family member 5 |
| TARDBP | TAR DNA-binding protein 43 (TDP-43) |
| TEK | TEK receptor tyrosine kinase (Tie-2) |
| TNF | Tumor necrosis factor |
| VSNL1 | Visinin-like protein 1 (VILIP-1) |

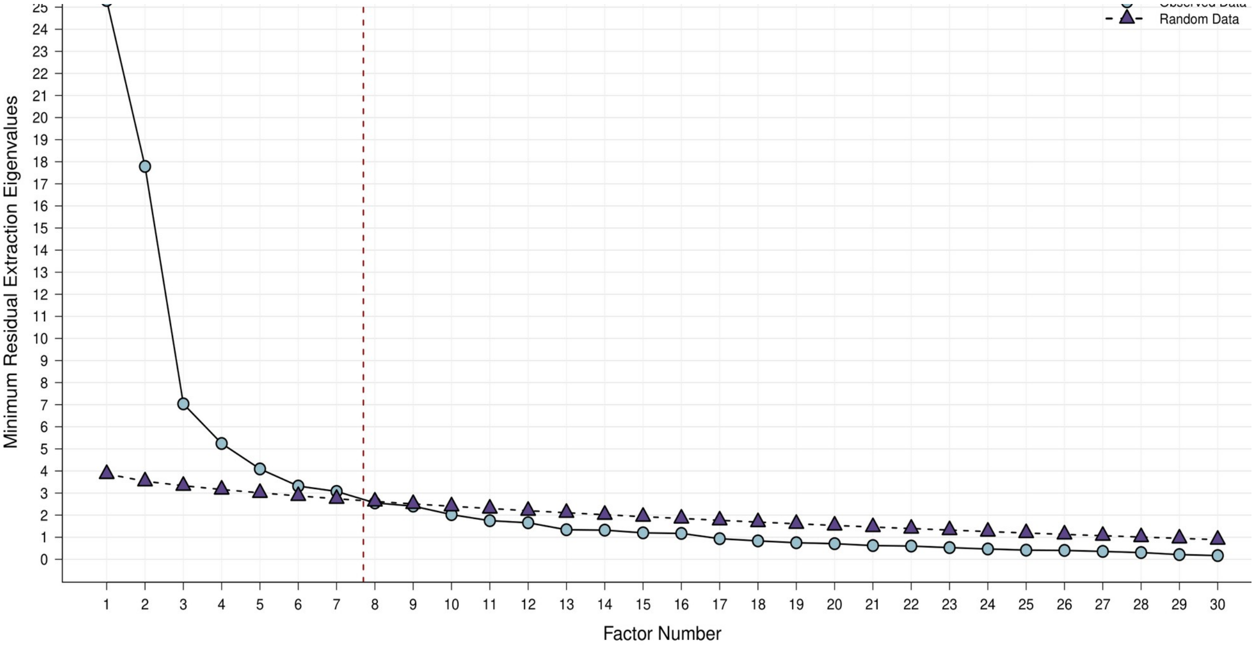


Figure S1 Parallel analysis for factor retention. Observed Minimum Residual (MinRes) eigenvalues from standardized plasma Nucleic acid-linked immuno-sandwich assay (NULISA) Protein Quantification (NPQ) values are compared with eigenvalues generated from random data. The observed eigenvalues exceeded the corresponding random eigenvalues for Factors 1 through 7; therefore, seven factors were retained for dimensionality reduction.

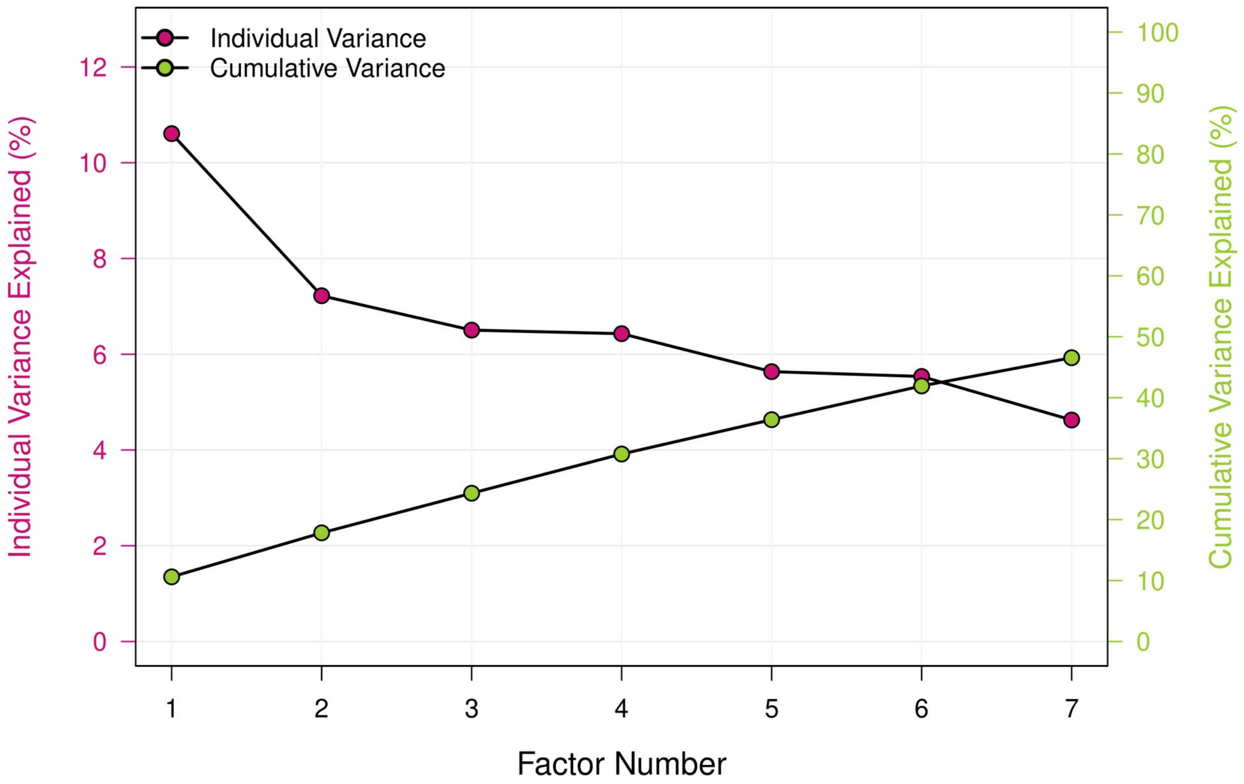


Figure S2 Variance explained by the retained factor solution. Individual and cumulative variance explained by the seven retained factors are shown. Factor 1 explained 10.6% of the variance, followed by Factor 2 (7.2%), Factor 3 (6.5%), Factor 4 (6.4%), Factor 5 (5.6%), Factor 6 (5.5%), and Factor 7 (4.6%), accounting for 46.4% of the total variance.

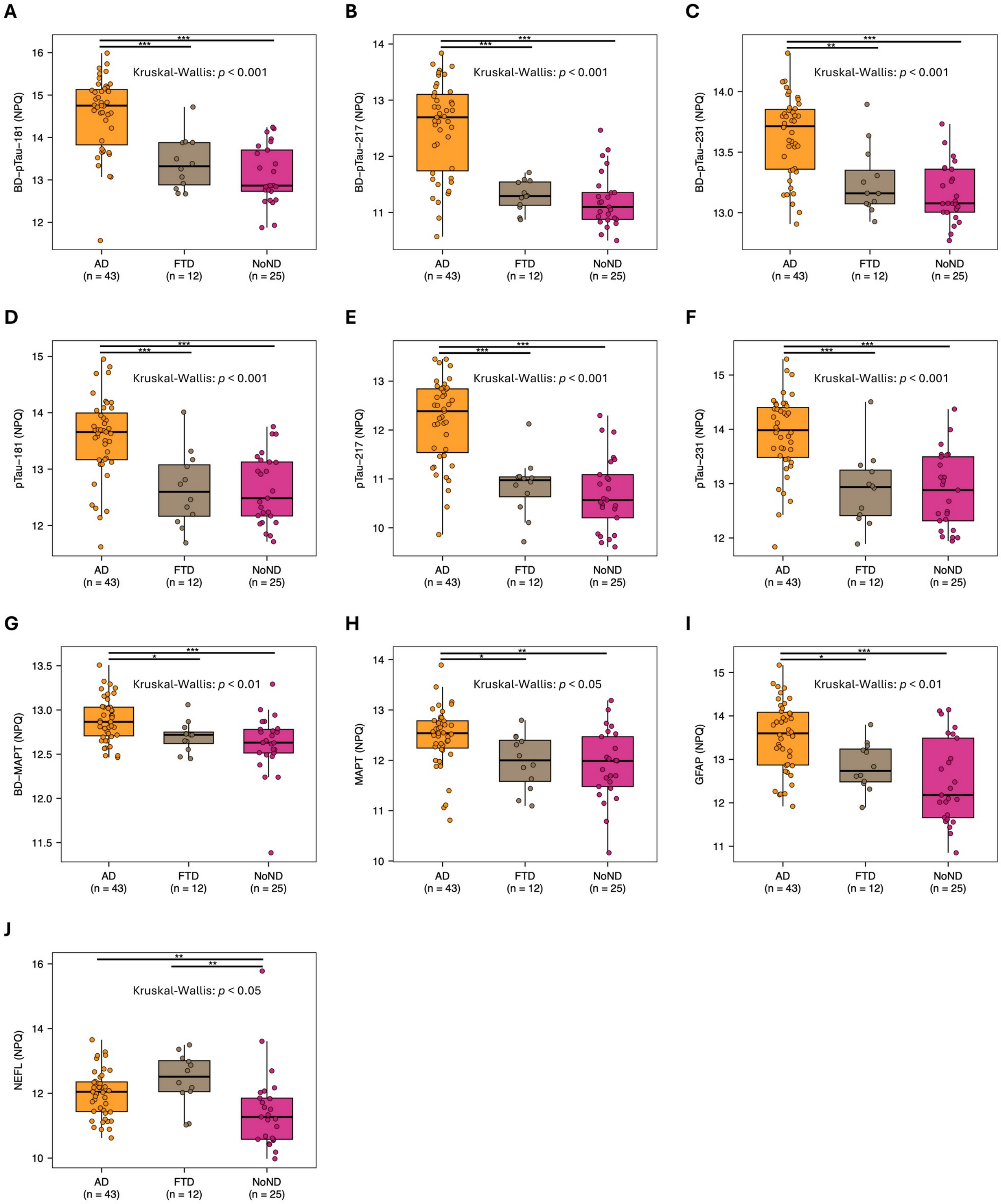


Figure S3 Group comparisons of plasma biomarkers across diagnostic groups. Nucleic acid-linked immuno-sandwich assay (NULISA) Protein Quantification (NPQ) values are shown for proteins with significant overall differences among Alzheimer’s disease (AD), frontotemporal dementia (FTD), and non-neurodegenerative disease (NoND). Overall group differences were assessed using Kruskal–Wallis tests with Benjamini–Hochberg false discovery rate (FDR) correction across proteins. Proteins with an FDR-adjusted overall $p<0.05$ were followed by Dunn pairwise comparisons with FDR adjustment across the three pairwise comparisons for each protein. The dementia with Lewy bodies (DLB) group (n=5) was excluded from inferential group comparisons and is not shown because of the small sample size. Full protein names are provided in Table S1.

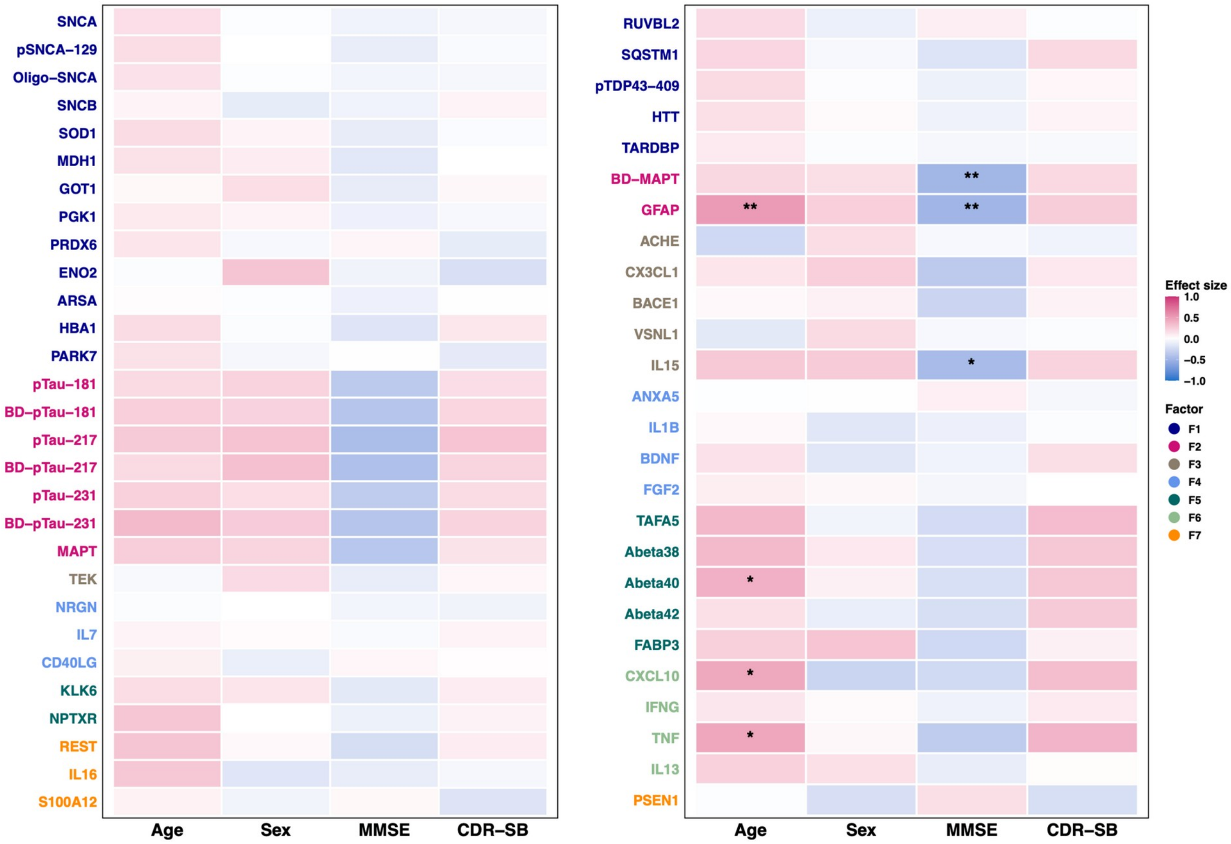


Figure S4 Associations of plasma proteins with demographic and clinical measures in the AD subgroup. Associations of primary and secondary plasma protein NULISA Protein Quantification (NPQ) values with age, Mini-Mental State Examination (MMSE), and Clinical Dementia Rating–Sum of Boxes (CDR-SB) scores were assessed using Spearman correlations, whereas associations with sex were assessed using Wilcoxon rank-sum tests. Benjamini–Hochberg false discovery rate (FDR) correction was applied across proteins. *$p<0.05$, **$p<0.01$ and ***$p<0.001$. Full protein names are provided in Table S1.

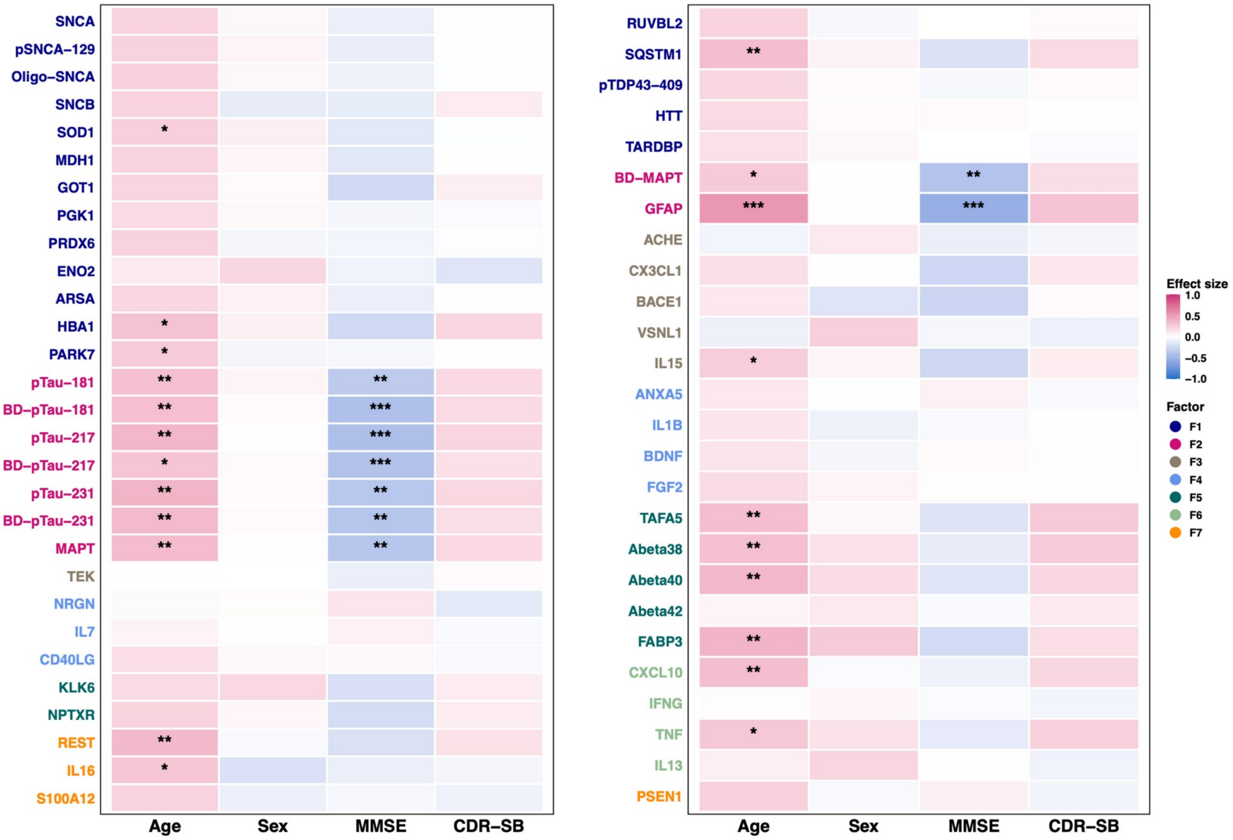


Figure S5 Associations of plasma proteins with demographic and clinical measures in the full cohort. Associations of primary and secondary plasma protein NULISA Protein Quantification (NPQ) values with age, Mini-Mental State Examination (MMSE), and Clinical Dementia Rating–Sum of Boxes (CDR-SB) scores were assessed using Spearman correlations, whereas associations with sex were assessed using Wilcoxon rank-sum tests. Benjamini–Hochberg false discovery rate (FDR) correction was applied across proteins. *$p<0.05$, **$p<0.01$ and ***$p<0.001$. Full protein names are provided in Table S1.

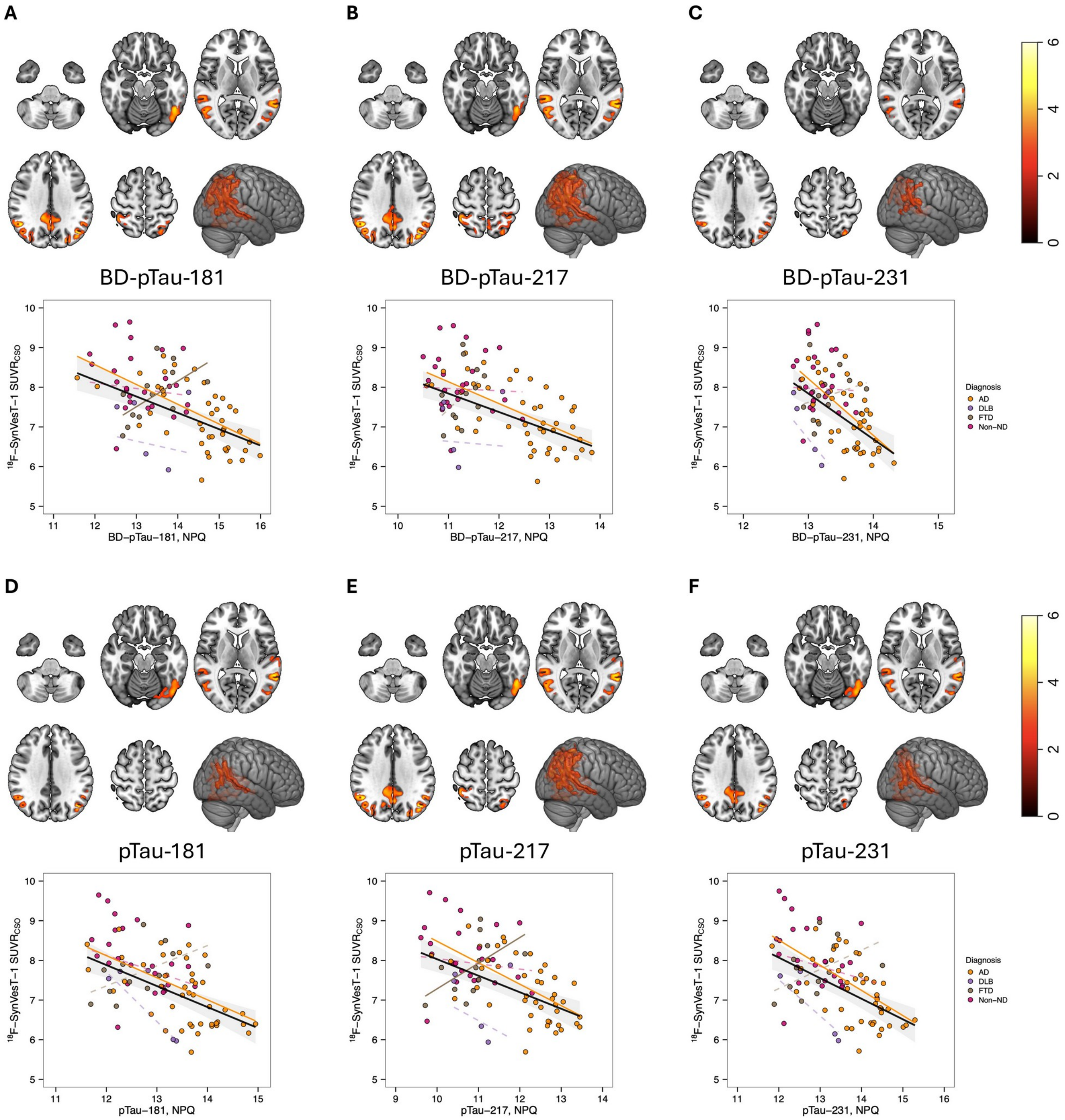


Figure S6 Associations between pTau species and partial-volume-corrected $^{18}$F-SynVesT-1 $SUVR_{CSO}$ in the full cohort. Panels show results for (A) BD-pTau-181, (B) BD-pTau-217, (C) BD-pTau-231, (D) pTau-181, (E) pTau-217, and (F) pTau-231. Analyses were corrected for age and sex. Clusters were considered significant at a cluster-level family-wise error (FWE)-corrected threshold of $p_{FWE}<0.05$, with an initial voxel-level threshold of $p_{uncorrected}<0.005$. Parametric T maps within significant clusters are shown; color bars indicate T values. Additionally, scatter plots visualize individual mean values within the significant cluster against the pTau NULISA Protein Quantification (NPQ) value. The black regression line represents the full cohort; colored lines show the associations within each diagnostic group, with solid lines indicating significant and dashed lines non-significant associations. No correlation statistics are shown, as these values were extracted from clusters defined by the same analysis.

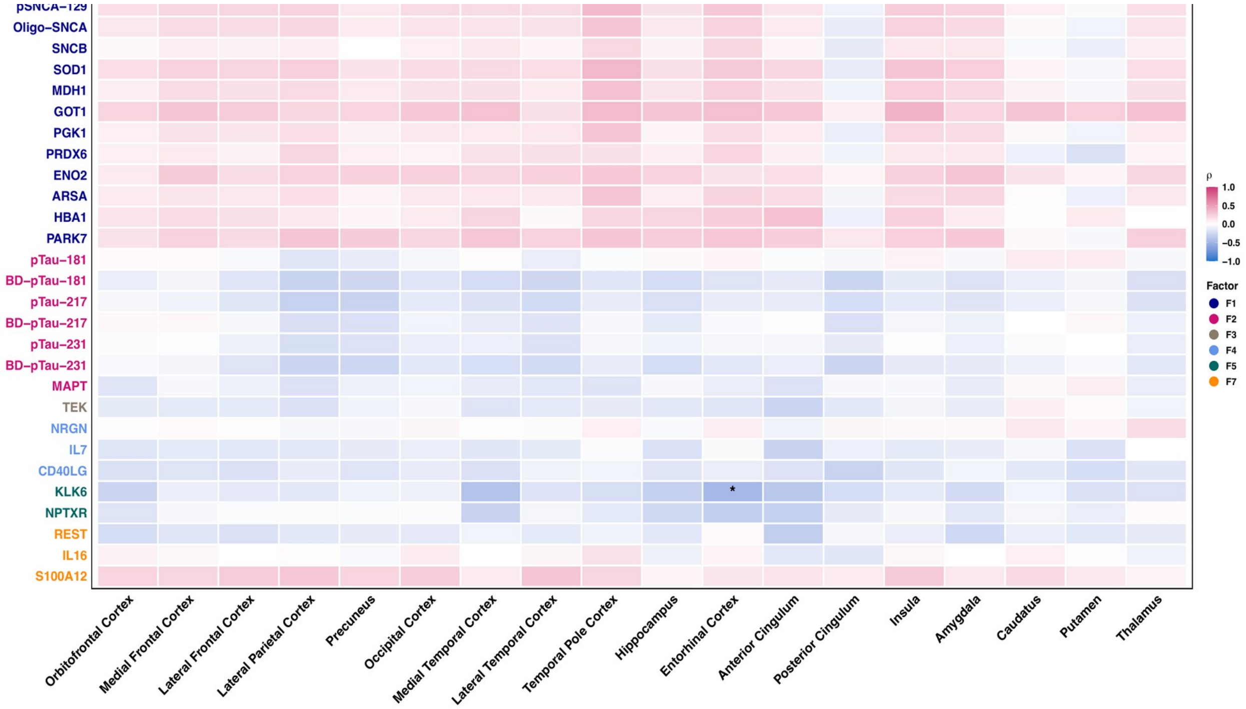


Figure S7 Associations between primary plasma proteins and partial-volume-corrected SV2A binding in the Alzheimer’s disease (AD) subgroup. The heatmap shows age- and sex-adjusted partial Spearman correlations between plasma NULISA Protein Quantification (NPQ) values and regional partial-volume-corrected $^{18}$F-SynVesT-1 $SUVR_{CSO}$ across predefined volumes of interest (VOIs). Benjamini–Hochberg false discovery rate (FDR) correction was applied for each biomarker across VOIs. The color scale represents Spearman’s rho, with statistical significance indicated after FDR correction. Full protein names are provided in Table S1.

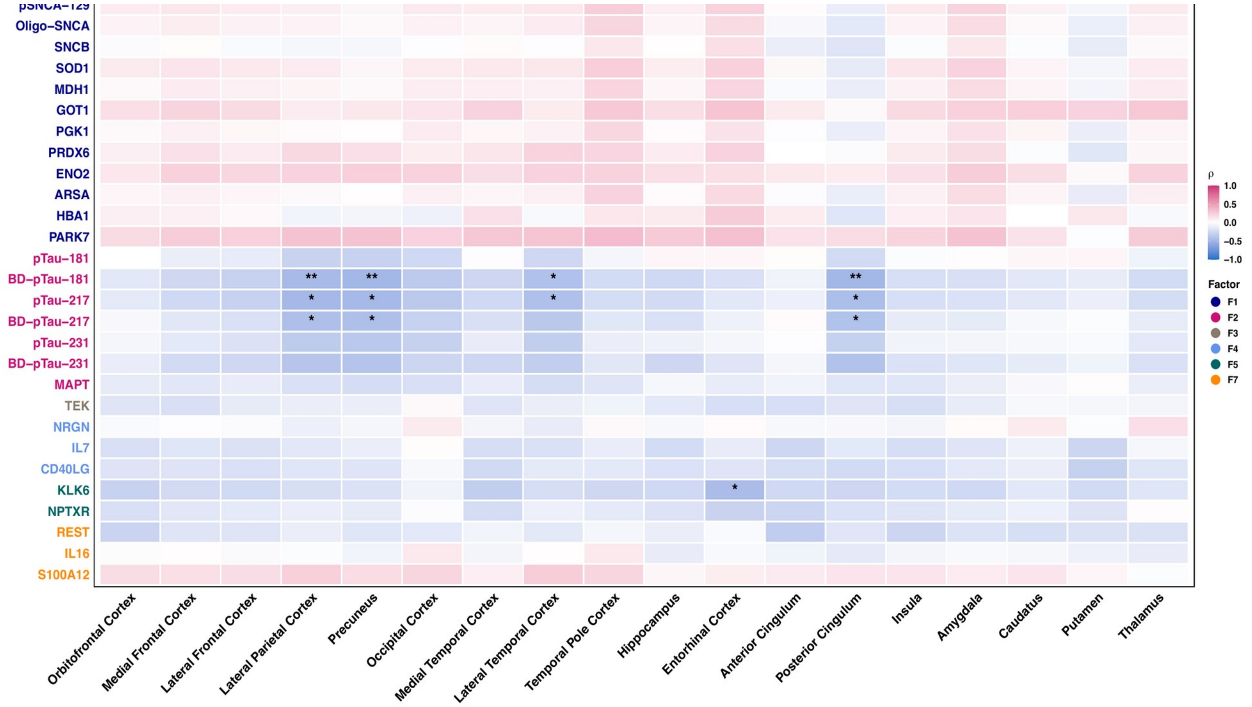


Figure S8 Associations between primary plasma proteins and non-partial-volume-corrected SV2A binding in the Alzheimer’s disease (AD) subgroup. The heatmap shows age- and sex-adjusted partial Spearman correlations between plasma NULISA Protein Quantification (NPQ) values and regional non-PVC $^{18}F$-SynVesT-1 $SUVR_{CSO}$ across predefined volumes of interest (VOIs). Benjamini–Hochberg false discovery rate (FDR) correction was applied for each biomarker across VOIs. The color scale represents Spearman’s rho, with statistical significance indicated after FDR correction. Full protein names are provided in Table S1.

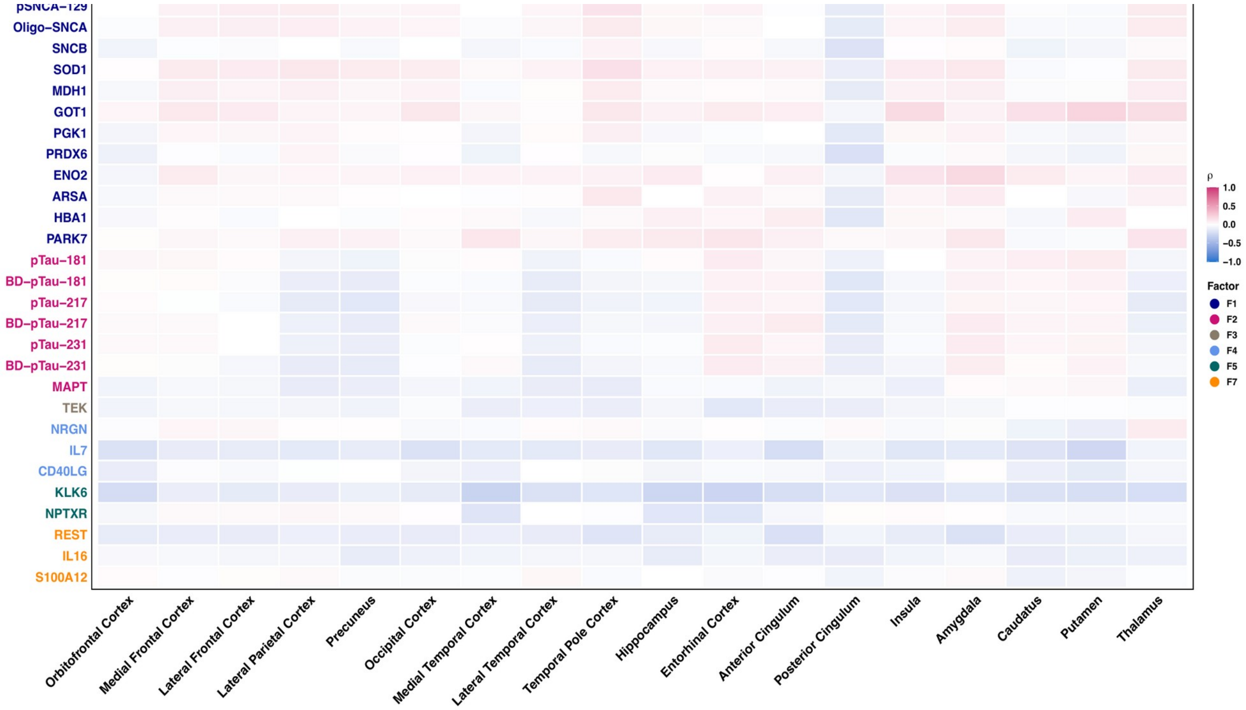



Figure S9 Associations between primary plasma proteins and partial-volume-corrected SV2A binding in the full cohort. The heatmap shows age- and sex-adjusted partial Spearman correlations between plasma NULISA Protein Quantification (NPQ) values and regional partial-volume-corrected $^{18}F$-SynVesT-1 $SUVR_{CSO}$ across predefined volumes of interest (VOIs). Benjamini–Hochberg false discovery rate (FDR) correction was applied for each biomarker across VOIs. The color scale represents Spearman’s rho, with statistical significance indicated after FDR correction. Full protein names are provided in Table S1.

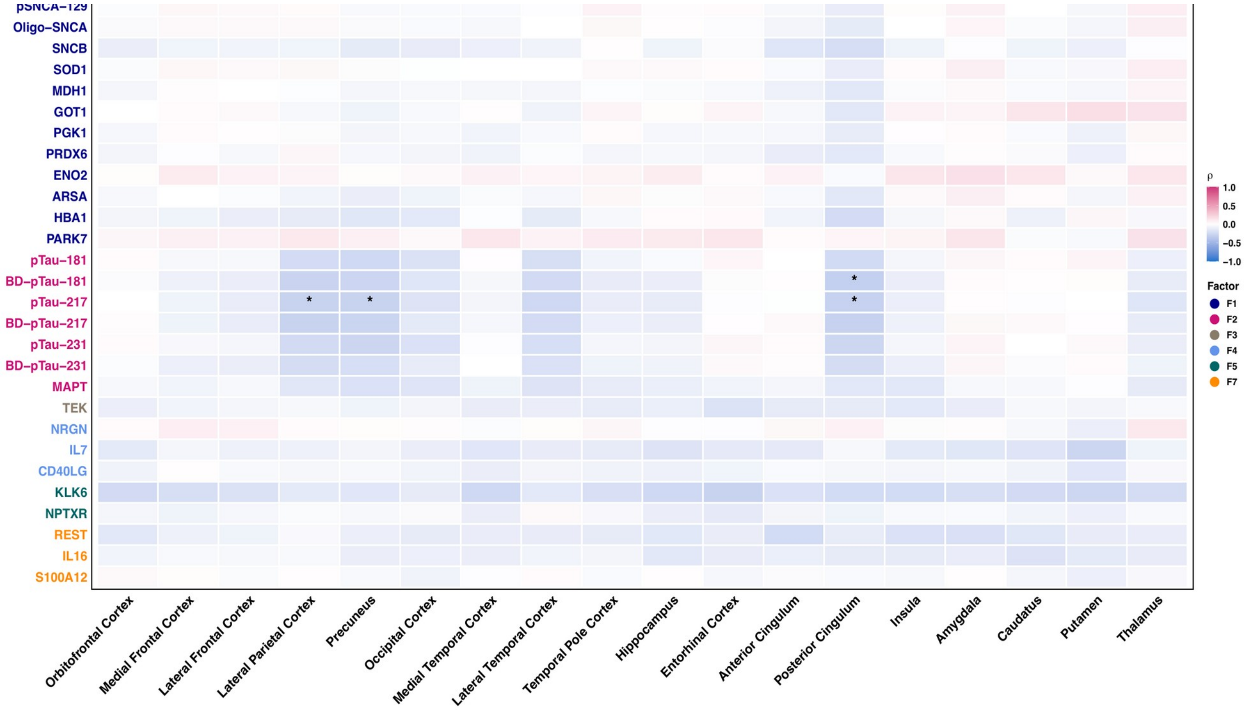


Figure S10 Associations between primary plasma proteins and non-partial-volume-corrected SV2A binding in the full cohort. The heatmap shows age- and sex-adjusted partial Spearman correlations between plasma NULISA Protein Quantification (NPQ) values and regional non-PVC $^{18}F$-SynVesT-1 $SUVR_{CSO}$ across predefined volumes of interest (VOIs). Benjamini–Hochberg false discovery rate (FDR) correction was applied for each biomarker across VOIs. The color scale represents Spearman’s rho, with statistical significance indicated after FDR correction. Full protein names are provided in Table S1.

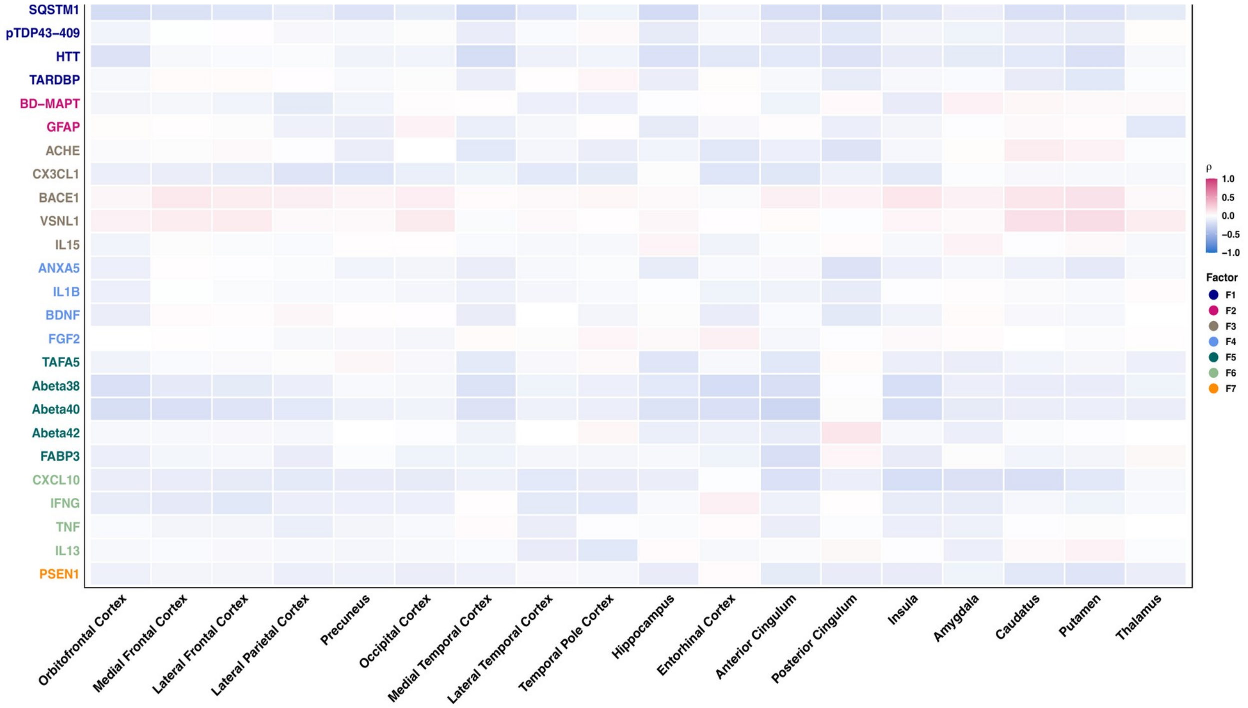


Figure S11 Associations between secondary plasma proteins and partial-volume-corrected SV2A binding in the full cohort. The heatmap shows age- and sex-adjusted partial Spearman correlations between plasma NULISA Protein Quantification (NPQ) values and regional partial-volume-corrected $^{18}$F-SynVesT-1 $SUVR_{CSO}$ across predefined volumes of interest (VOIs). Benjamini–Hochberg false discovery rate (FDR) correction was applied for each biomarker across VOIs. The color scale represents Spearman’s rho, with statistical significance indicated after FDR correction. Full protein names are provided in Table S1.

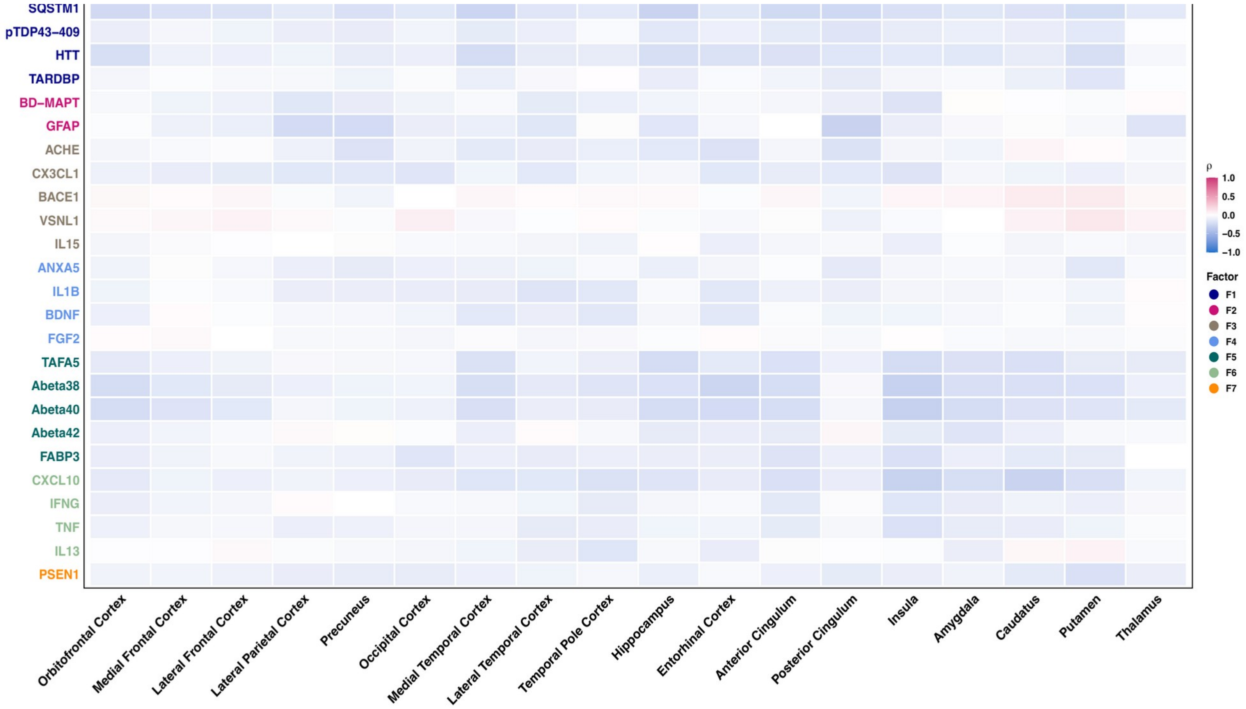


Figure S12 Associations between secondary plasma proteins and non-partial-volume-corrected SV2A binding in the full cohort. The heatmap shows age- and sex-adjusted partial Spearman correlations between plasma NULISA Protein Quantification (NPQ) values and regional non-PVC $^{18}F$-SynVesT-1 $SUVR_{CSO}$ across predefined volumes of interest (VOIs). Benjamini–Hochberg false discovery rate (FDR) correction was applied for each biomarker across VOIs. The color scale represents Spearman’s rho, with statistical significance indicated after FDR correction. Full protein names are provided in Table S1.

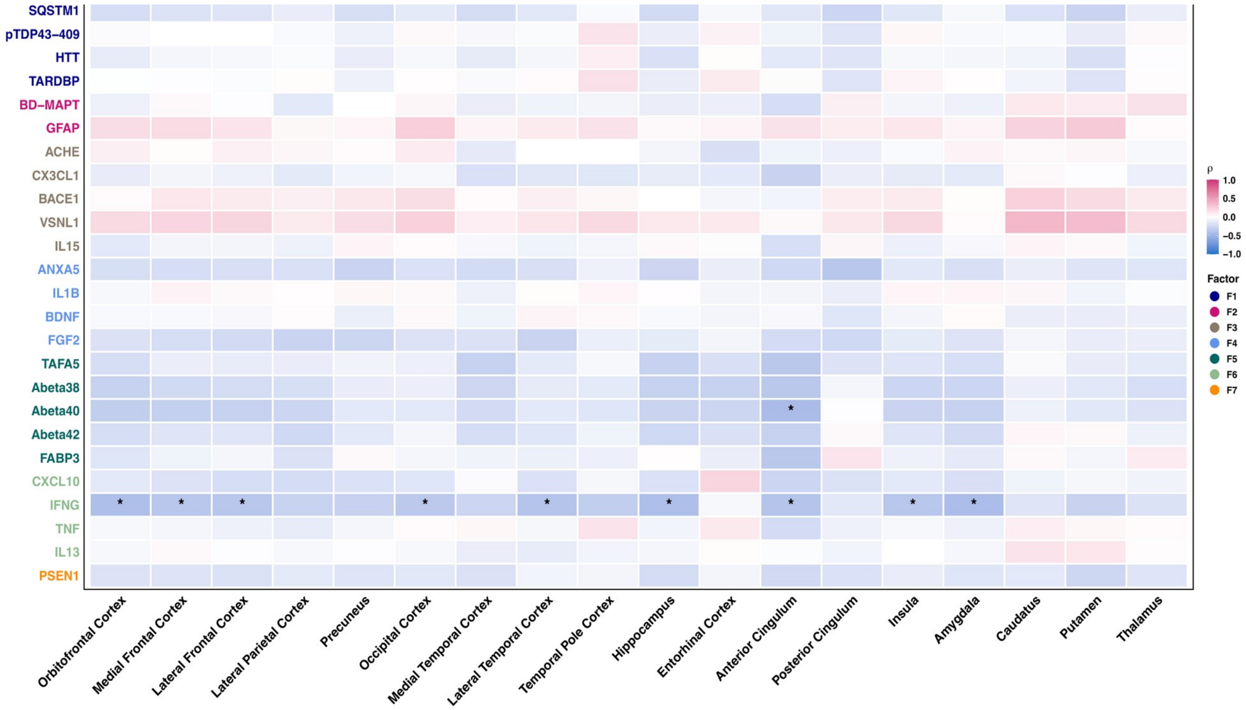


Figure S13 Associations between secondary plasma proteins and partial-volume-corrected SV2A binding in the Alzheimer’s disease (AD) subgroup. The heatmap shows age- and sex-adjusted partial Spearman correlations between plasma NULISA Protein Quantification (NPQ) values and regional partial-volume-corrected $^{18}$F-SynVesT-1 $SUVR_{CSO}$ across predefined volumes of interest (VOIs). Benjamini–Hochberg false discovery rate (FDR) correction was applied for each biomarker across VOIs. The color scale represents Spearman’s rho, with statistical significance indicated after FDR correction. Full protein names are provided in Table S1.

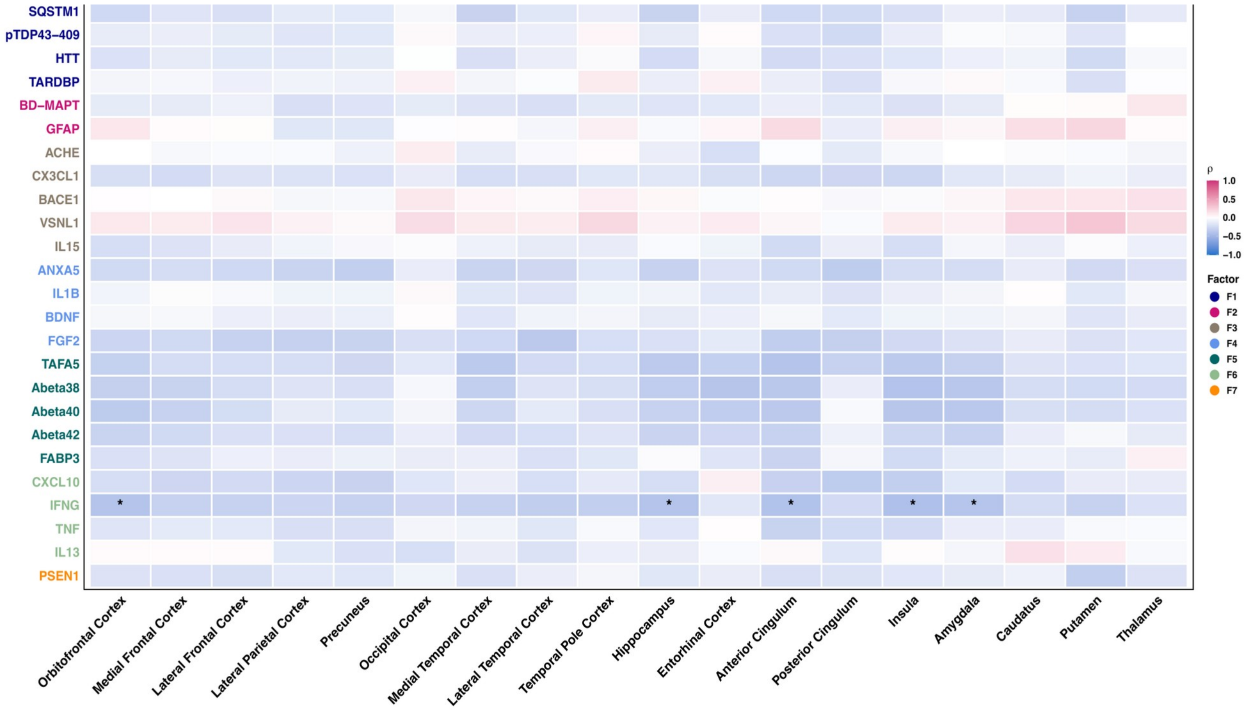


Figure S14 Associations between secondary plasma proteins and non-partial-volume-corrected SV2A binding in the Alzheimer’s disease (AD) subgroup. The heatmap shows age- and sex-adjusted partial Spearman correlations between plasma NULISA Protein Quantification (NPQ) values and regional non-PVC $^{18}F$-SynVesT-1 $SUVR_{CSO}$ across predefined volumes of interest (VOIs). Benjamini–Hochberg false discovery rate (FDR) correction was applied for each biomarker across VOIs. The color scale represents Spearman’s rho, with statistical significance indicated after FDR correction. Full protein names are provided in Table S1.

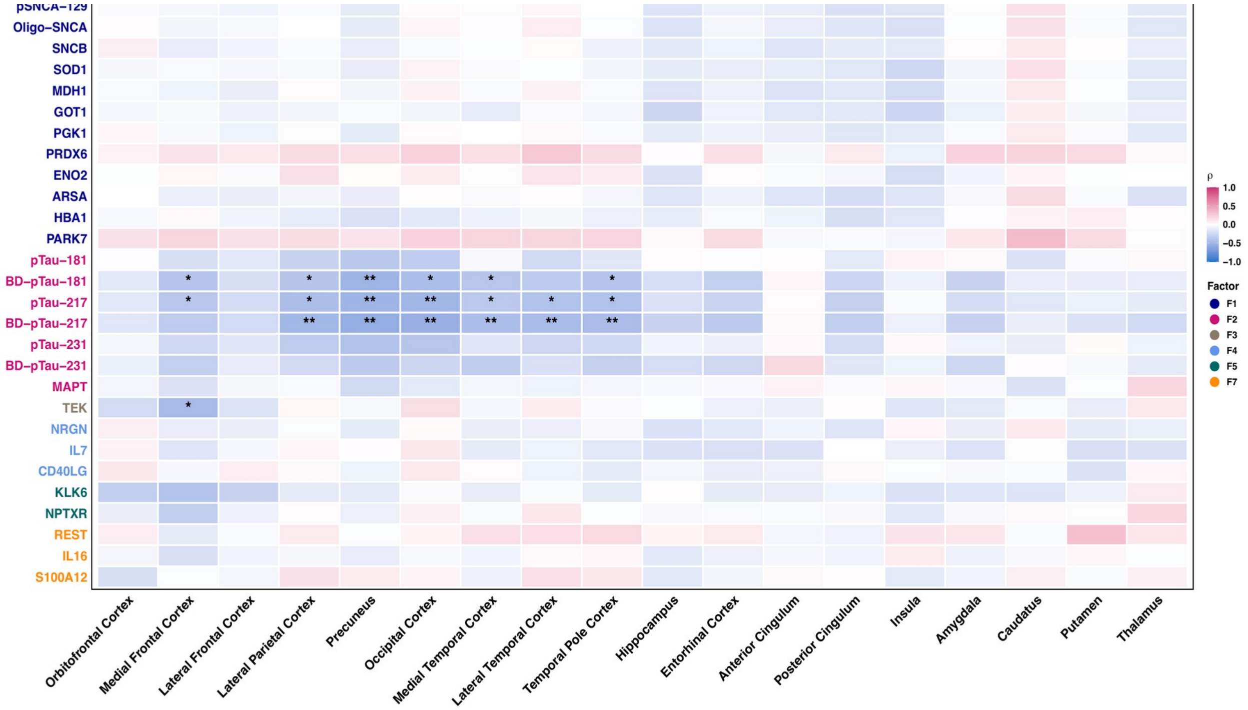


Figure S15 Associations between primary plasma proteins and regional brain volumes in the AD subgroup. The heatmap shows associations between plasma NULISA Protein Quantification (NPQ) values and total-intracranial-volume-normalized regional volumes across predefined volumes of interest (VOIs). Benjamini–Hochberg false discovery rate (FDR) correction was applied for each biomarker across VOIs. The color scale represents the direction and magnitude of the association, with statistical significance indicated after FDR correction. Full protein names are provided in Table S1.

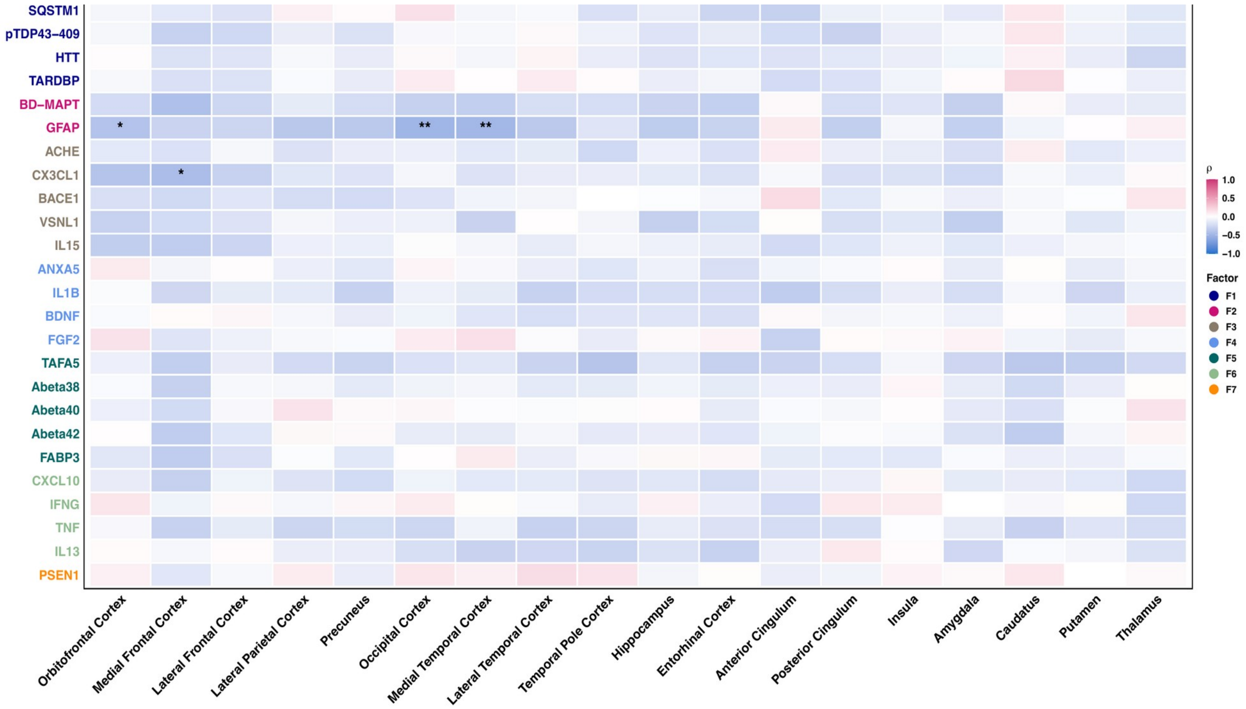


Figure S16 Associations between secondary plasma proteins and regional brain volumes in the AD subgroup. The heatmap shows associations between plasma NULISA Protein Quantification (NPQ) values and total-intracranial-volume-normalized regional volumes across predefined volumes of interest (VOIs). Benjamini–Hochberg false discovery rate (FDR) correction was applied for each biomarker across VOIs. The color scale represents the direction and magnitude of the association, with statistical significance indicated after FDR correction. Full protein names are provided in Table S1.

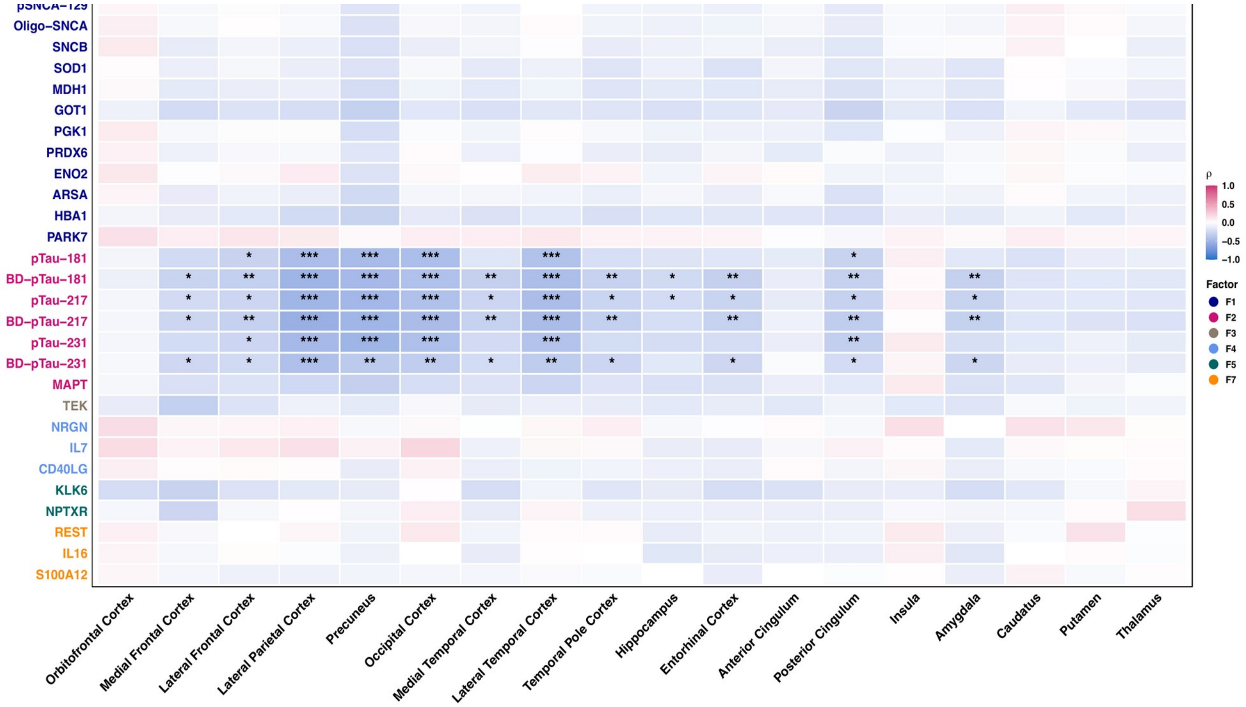


Figure S17 Associations between primary plasma proteins and regional brain volumes in the full cohort. The heatmap shows associations between plasma NULISA Protein Quantification (NPQ) values and total-intracranial-volume-normalized regional volumes across predefined volumes of interest (VOIs). Benjamini–Hochberg false discovery rate (FDR) correction was applied for each biomarker across VOIs. The color scale represents the direction and magnitude of the association, with statistical significance indicated after FDR correction. Full protein names are provided in Table S1.

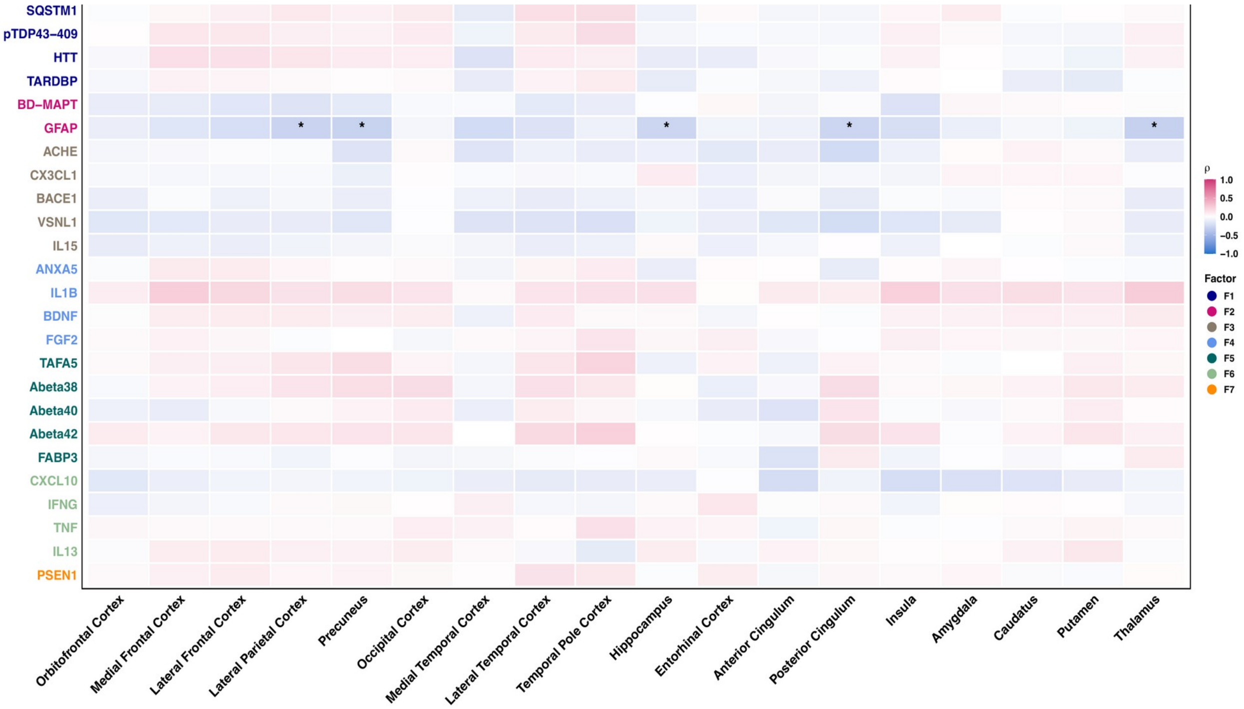


Figure S18 Associations between secondary plasma proteins and regional brain volumes in the full cohort. The heatmap shows associations between plasma NULISA Protein Quantification (NPQ) values and total-intracranial-volume-normalized regional volumes across predefined volumes of interest (VOIs). Benjamini–Hochberg false discovery rate (FDR) correction was applied for each biomarker across VOIs. The color scale represents the direction and magnitude of the association, with statistical significance indicated after FDR correction. Full protein names are provided in Table S1.
